# Rapid and Minimally Instrumented Enzymatic Assay for Measuring Cumulative and Recent HIV Drug Exposure

**DOI:** 10.64898/2026.12.09.26370082

**Authors:** Carrie H. Lin, Willow A. Chernoske, Megan M. Chang, Maya A. Singh, Catherine Rodgers, Cosette Craig, Rafael E. Rivera, Kenneth K. Mugwanya, Peter L. Anderson, Ayokunle O. Olanrewaju

## Abstract

Despite the efficacy of antiretroviral medications used in human immunodeficiency virus (**HIV**) prevention and treatment, subtherapeutic drug concentrations that arise due to behavioral and biological factors lead to HIV acquisition, virologic breakthrough, and drug resistance. Drug concentration monitoring is routinely used in clinical trials to investigate treatment failure and can improve HIV care outcomes. Liquid chromatography tandem mass spectrometry (**LC-MS/MS**) is the gold standard for measuring antiretroviral drugs but is slow, expensive, and centralized. Here we validate the REverse transcriptase ACTivity with CRISPR (**REACTR**) enzymatic assay for rapid and inexpensive measurement of cumulative and recent HIV drug exposure. We optimized REACTR to measure clinically relevant concentrations of tenofovir diphosphate (**TFV-DP**) and emtricitabine triphosphate (**FTC-TP**) in dried blood spots, which indicate cumulative and recent antiretroviral exposure, respectively. Using a streamlined sample preparation process, DNA templates that account for the chemical structure of the drug of interest, and CRISPR reporter complexes, REACTR selectively measured TFV-DP and FTC-TP spiked in blood. REACTR lateral flow assay (**LFA**) measured TFV-DP and FTC-TP in clinical samples in < 2 hours and correlated with LC-MS/MS with Spearman’s ρ = 0.925 and 0.900, respectively (p < 0.0001, N = 30). REACTR-LFA with leave-on-out cross validation correctly classified clinical samples above the threshold for adequate cumulative exposure (700 fmol/punch TFV-DP) with 93.3% sensitivity and 93.3% specificity and detectable recent exposure (100 fmol/punch FTC-TP) 94.4% sensitivity and 91.7% specificity. REACTR’s accuracy, low cost, and speed highlight its potential to enable HIV drug concentration monitoring at the point of need.

**ONE-SENTENCE SUMMARY:** We demonstrate sensitive and selective measurement of cumulative and recent exposure to HIV medication with a rapid and inexpensive enzymatic assay.

## INTRODUCTION

Antiretroviral therapy (**ART**) has transformed Human Immunodeficiency Virus (**HIV**) from a death sentence into a manageable and potentially untransmittable chronic condition. In 2025 alone, 32.1 million people received ART (*1*). When provided as pre-exposure prophylaxis (**PrEP**), antiretroviral drugs prevent HIV acquisition despite exposure events. Over 3.5 million people received PrEP in 2023 (15% of the global target) (*2, 3*). However, ART and PrEP efficacy relies on consistent and sustained adherence, and subtherapeutic drug concentrations are a key predictor of ART and PrEP failure (*4–6*). A global systematic review and meta-analysis found that 38% of people taking PrEP had suboptimal adherence and 41% discontinued use within 6 months of initiation (*7*). Meanwhile, over 40% of people living with HIV in the U.S had suboptimal adherence to ART as estimated by proportion of days covered by pharmacy refills (*8*). The World Health Organization (**WHO**) recommends enhanced adherence counselling after virologic failure which is supported with a menu of strategies to improve adherence (*9, 10*). However, barriers to sustained HIV medication adherence are multi-factorial, including but not limited to, mental and physical health, literacy, substance use, healthcare access, stigma, transportation, high cost, etc. (*3, 9, 11, 12*). Recently approved and emerging long-acting antiretrovirals like lenacapavir (injected once every 6 months), cabotegravir (injected once every 2 months), and alimatravir (taken orally once every month) have the potential to improve the efficacy of HIV treatment and prevention, especially among people with adherence challenges (*13–16*). Despite their demonstrated efficacy in clinical trials and potential to transform the global response to the HIV epidemic, the relatively high cost and limited access to these drugs may delay roll out in global health contexts, especially given recent disruptions to the HIV funding landscape (*17–19*). In addition, most clinical trials of long-acting antiretrovirals have so far excluded people with histories of treatment failure and adherence challenges, limiting approval and immediate use among those who might most benefit (*20*). We therefore anticipate that daily oral antiretroviral drugs will remain a key part of HIV treatment and prevention for the foreseeable future.

A combination of daily oral TLD — Tenofovir (**TFV**), Lamivudine (**3TC**), and Dolutegravir (**DTG**) — is the WHO recommended first-line ART regimen, while daily oral or on-demand TFV-Emtricitabine (**FTC**) is FDA approved for oral PrEP (*21*). Oral TFV-FTC accounted for over 99.7% of global PrEP initiation from 2012 – 2025 (*22*). Nucleos(t)ide reverse transcriptase inhibitors (**NRTI**s) including TFV, 3TC and FTC form the backbone of most HIV treatment and prevention regimens. The active forms of NRTIs terminate complementary DNA (**cDNA**) synthesis by HIV reverse transcriptase (**RT**) to prevent viral replication, and their accumulation in red blood cells (**RBC**s) (*23*) make them excellent markers of antiretroviral drug exposure (*24, 25*). Tenofovir diphosphate (**TFV-DP**), the active intracellular form of TFV, has a half-life of 17 days in RBCs, thereby indicating cumulative exposure to oral ART or PrEP over the preceding 6 – 8 weeks (*24–28*). Meanwhile, emtricitabine’s intracellular metabolite, emtricitabine triphosphate (**FTC-TP**), has a half-life of 35 hours in RBCs and reflects dosing in the preceding 48 – 72 hours. TFV-DP and FTC-TP concentrations provide objective information about ART and PrEP adherence and correlate with HIV outcomes like virologic failure (*27, 29*), drug resistance (*27, 30*), HIV acquisition on PrEP (*31*), and loss to follow up in PrEP studies (*32*). Most HIV clinical trials — including vaccine, drug, and behavioral studies — now use drug concentrations to interpret trial results, especially since TFV-containing oral PrEP/ART is the control arm in most studies (*13, 15, 33*). Drug concentrations have also been provided as an intervention in PrEP implementation studies, along with other adherence support strategies, and are shown to improve HIV prevention efficacy (*10, 34, 35*).

Liquid chromatography tandem mass spectrometry (**LC-MS/MS**) is the gold standard method for measuring antiretroviral drug concentrations across various sample matrices (e.g. blood, urine, hair) (*34, 24, 35*). LC-MS/MS was used to generate well-defined steady-state TFV-DP concentration thresholds in dried blood spots (**DBS**) that predict virologic failure in ART (*31, 36*) and HIV acquisition in PrEP (*24, 26, 29, 37*). LC-MS/MS TFV-DP concentrations of 350, 700, and 1250 fmol/punch correspond to 2, 4, and 7 doses/week, respectively, in directly observed therapy trials when using 70:30 methanol: water extraction methods (*24–26*). The 700 fmol/punch TFV-DP threshold represents adequate adherence with minimal risk of HIV infection among people receiving oral PrEP (*31, 38*). However, only a handful of labs globally provide LC-MS/MS drug testing because of the need for specialized and expensive equipment, highly trained operators, and centralized laboratory infrastructure (*10, 39*). Routine HIV drug concentration measurement by LC-MS/MS is often unavailable even in highly-resourced centralized laboratory settings and is incompatible with the decentralized, community-based service delivery models that are increasingly the focus in high HIV burden countries (*11, 40*).

Antibody-based lateral flow assays (**LFA**) offer a point-of-care alternative for HIV drug concentration monitoring (*41–43*). Drug concentration feedback with urine TFV LFAs led to improved PrEP efficacy in implementation trials (*42, 44, 45*). Nevertheless, TFV has a short half-life (∼15 hours) in urine and its measurement is susceptible to “white coat adherence” where people may be routinely non-adherent but take their medications just before visiting a healthcare provider (*46–48*).

Enzyme activity assays that measure the active intracellular forms of nucleotide analog drugs offer an alternative paradigm for measuring HIV drug concentrations. The REverse TRanscrIptase Chain Termination (**RESTRICT**) assay measured NRTIs (including TFV-DP, FTC-TP, and 3TC-TP) based on the drugs’ inhibition of cDNA synthesis by HIV-RT using end-point intercalating dyes (*49–51*). RESTRICT was validated with 74 DBS from a clinical pharmacokinetic study and showed excellent correlation with LC-MS/MS TFV-DP concentrations while using DNA synthesis reagents and fluorescence readout equipment that are more readily available in clinical labs than LC-MS/MS (*52*). We expanded RESTRICT to measure non-nucleoside reverse transcriptase inhibitors (**NNRTI**s) that target a binding pocket on HIV-RT in a revised REverse transcriptase ACTivity (**REACT**) assay (*53*). We showed that REACT could measure NNRTIs (such as rilpivirine used in long-acting injectable treatments and dapivirine used in vaginal rings for HIV prevention) spiked in plasma with comparable performance between a $30,000 benchtop microplate reader and a $300 handheld fluorometer (*53*).

We then integrated REACT with CRISPR (**REACTR**) for real-time fluorescence readout and demonstrated selective detection of synthesized cDNA in the presence of background genomic DNA and peripheral blood mononuclear cell (**PBMC**) lysates (*53*). We also streamlined the sample processing workflow required for RESTRICT and showed that REACTR could be expanded to measure ganciclovir triphosphate (**GCV-TP**), an antiviral used for cytomegalovirus (**CMV**) disease (*54*). However, REACTR has not been validated with clinical samples from people receiving HIV medication, and all prior enzymatic assays for HIV drug concentration monitoring used fluorescence readout, which limits deployment in low-resource and point-of-care settings due to instrumentation requirements and associated costs.

CRISPR-based diagnostics have been adapted for LFA readout of DNA amplification reactions for pathogen detection in point-of-care settings (*55–58*) but have not yet been applied to activity-based assays for therapeutic drug monitoring. Here, we integrate LFA readout into REACTR for selective and sensitive detection of TFV-DP and FTC-TP in PrEP clinical samples. Both fluorescence and LFA readouts show excellent agreement with LC-MS/MS at thresholds indicating cumulative and recent drug exposure. This work establishes a foundation for rapid, inexpensive, and accurate HIV drug concentration testing at the point of need.

## RESULTS

### REACTR provides fluorescence or lateral flow readout of nucleotide analog drug concentrations

REACTR can measure markers of recent and cumulative exposure from one DBS sample. When combined with existing enhanced adherence intervention strategies, REACTR can provide objective drug concentration feedback to inform clinical recommendations (**Fig 1A**). REACTR can be modified to provide different readout modalities, enabling flexibility for clinical labs with fluorescence readers or point-of-care settings that necessitate minimal instrumentation. With the same DNA synthesis reagents, a FAM-quencher reporter provides fluorescence readout while a FAM–biotin reporter enables LFA detection. At high nucleotide analog concentrations, cDNA synthesis terminates, Cas12a remains inactive, and reporters remain intact; meanwhile at low nucleotide analog concentrations, full-length cDNA is synthesized, Cas12a is activated, and reporters are cleaved **(Fig 1B)**. Uncleaved FAM-quencher reporters produce low fluorescence, while cleaved FAM-quencher reporters provide real-time signal that correlates with HIV-RT activity (**Fig 1C).** Conversely, uncleaved FAM-biotin reporters are captured at the LFA test line, producing a strong test signal that indicates inhibited RT activity, while cleaved reporters are not captured (**Fig 1D**).

**Fig. 1:**
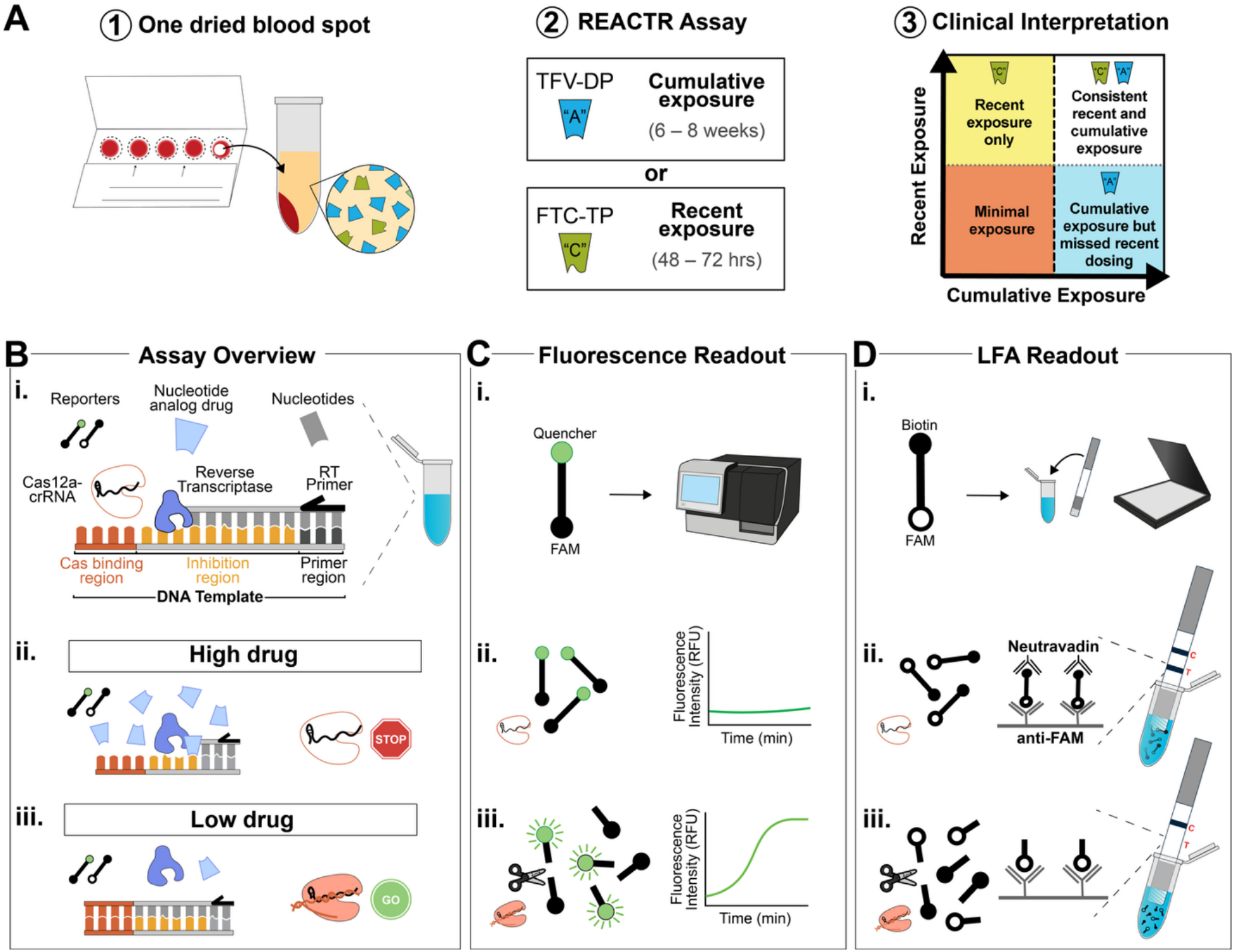
The REACTR assay provides fluorescence or lateral flow readout of nucleotide analog concentrations based on inhibition of cDNA synthesis by HIV RT. (**A**) REACTR can separately measure TFV-DP and FTC-TP from one DBS spot, and recent and cumulative NRTI exposure can support clinical interpretations. (**B**) At high drug concentrations, cDNA chain termination occurs and reporters remain intact; at low drug concentrations, full-length cDNA activates CRISPR enzymes that cleave reporters. (**C**) FAM–quencher reporters provide real-time fluorescence readout when cleaved. (**D**) FAM–biotin reporters enable LFA readout that can be scanned to quantify signal.

### Fluorescence REACTR accurately distinguishes TFV-DP exposure thresholds in PrEP clinical samples

Real-time REACTR fluorescence detected clinically relevant TFV-DP concentrations spiked in DBS eluate (**Fig 2A)**. Across three independent DBS samples, inhibition curves at 60 minutes **(Fig 2B, S1)** had a 50% inhibition concentration (**IC_50_**) of 21.9 nM [95% confidence interval (**CI**): 19.6 to 24.6 nM]. The coefficient of variation (**CV**) was 6.44%. The limit of detection (**LoD**) was 7.38 nM TFV-DP, corresponding to 510.64 fmol/punch.

**Fig. 2:**
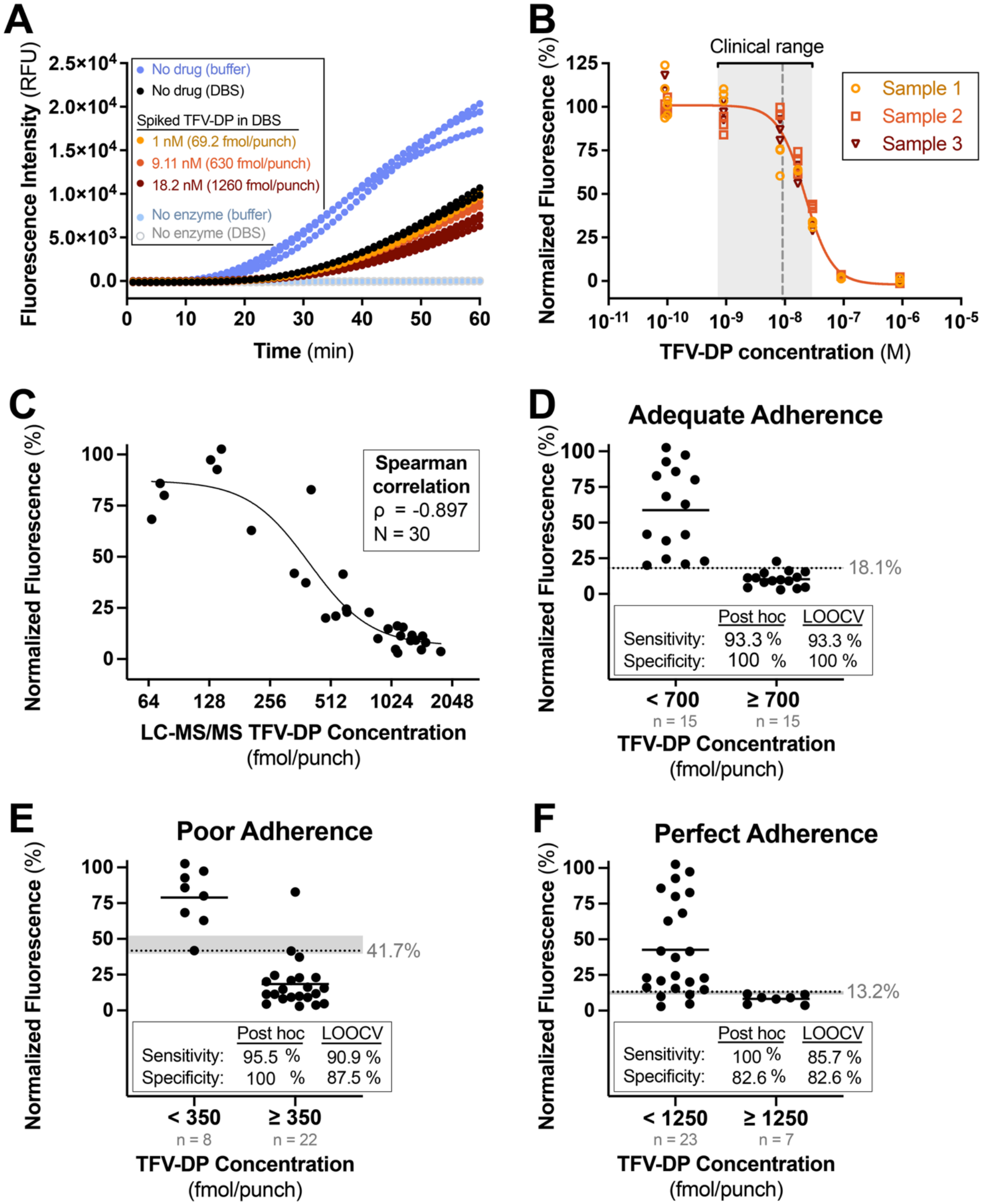
REACTR fluorescence measurements accurately indicate TFV-DP concentrations in clinical samples. **(A)** Real-time REACTR fluorescence curves can detect TFV-DP spiked in DBS eluate at clinically relevant concentrations for people receiving PrEP. **(B)** At a 60-min reaction timepoint, the enzyme inhibition curve for spiked TFV-DP had low variability across 3 technical replicates from three DBS donors not receiving antiretroviral drugs. The gray shaded region represents the TFV-DP clinical range (Table 1), and the vertical dotted line represents the adequate adherence threshold. **(C)** Normalized REACTR fluorescence values correlated with LC-MS/MS TFV-DP concentrations for clinical DBS samples (N = 30). Normalized REACTR distinguished samples above steady state adherence benchmark concentrations for (**D**) adequate, (**E**) poor, and (**F**) perfect adherence. Dotted horizontal lines represent the respective post-hoc cutoff values, and the horizontal gray band represent the LOOCV cutoff range. Each point in C-F represents the mean of 2 technical replicates.

**Table 1:** Clinical Ranges for Nucleotide Analog Drugs. Summary of the clinical ranges for TFV-DP and FTC-TP used for assay optimization.

| **Pro-Drug** | **NRTI** | **Nucleotide Analog** | **Clinical Range in REACTR\***<br>(fmol/3mm punch) | **Clinical Range in REACTR**<br>(nM) |
|---|---|---|---|---|
| Tenofovir disoproxil fumarate (**TDF**) | TFV-DP | Adenine (**A**) | 50 to 2000 | 0.72 to 28.9 |
| Emtricitabine (**FTC**) | FTC-TP | Cytosine (**C**) | 50 to 400 | 0.72 to 5.78 |

\* LC-MS/MS thresholds and adherence interpretations are taken from 70:30 methanol: water extraction *(26, 66)*. LC-MS/MS can quantify FTC-TP >100 fmol/punch and TFV-DP >2.5 fmol/punch *(26, 38, 66, 70)*.

We tested 30 clinical samples ranging from 73 to 1801 fmol/punch TFV-DP across 3 days from people receiving PrEP enrolled in the Women TDF-FTC Benchmark Study (NCT05057858) (**Fig S2A**) and compared REACTR with LC-MS/MS at poor (350 fmol/punch), adequate (700 fmol/punch), and perfect (1250 fmol/punch) exposure thresholds (*26, 38*). Raw REACTR florescence correlated with LC-MS/MS TFV-DP (Spearman ρ =-0.871 [95%CI:-0.939 to - 0.739], p < 0.0001) (**Fig S2B**). Areas under the receiver operating characteristic curve (**AUC**) at the adequate, poor, and perfect adherence thresholds were 0.964, 0.949, and 0.907, respectively (**Fig S2C**). The sensitivity and specificity of raw REACTR fluorescence at the adequate, poor, and perfect adherence thresholds were 80.0% and 100% (cutoff ≈ 159,000 RFU); 90.9% and 87.5% (cutoff ≈ 227,000 RFU); and 100% and 87.0% (cutoff ≈ 129,000 RFU), respectively (**Fig. S2D**).

Leave-One-Out Cross-Validation (**LOOCV**) was used to assess the stability of cutoffs across simulated training sets. For distinguishing samples above the adequate adherence threshold, LOOCV accuracy was 83.3%, with 80.0% sensitivity and 86.7% specificity (cutoff range = 159,000 – 167,000 RFU). For poor adherence, LOOCV yielded 80.0% accuracy, 77.3% sensitivity, and 87.5% specificity (cutoff range = 177,000 – 227,000 RFU). For perfect adherence, LOOCV yielded 86.7% accuracy, 100% sensitivity, and 82.6% specificity (cutoff range = 127,000 – 141,000 RFU).

Raw fluorescence of no drug controls (maximum signal) varied across the 3 days of testing (CV = 14.8% in buffer and 30.2% in DBS) **(Fig S2E).** To account for the day-to-day variation in maximum signal intensity, we normalized each day’s results to its no drug and no RT controls. Normalized fluorescence correlated with LC-MS/MS TFV-DP (Spearman ρ =-0.897 [95%CI: - 0.951 to-0.789], p < 0.0001) (**Fig 2C**) and followed the trend of spiked TFV-DP in DBS, with a slight shift towards lower fluorescence suggesting more sensitivity than spiked samples (**Fig S2F**). AUCs of normalized fluorescence at the adequate, poor, and perfect adherence thresholds were 0.991, 0.977, and 0.907, respectively (**Fig S2G**). A normalized cutoff of 18.1% had 93.3% sensitivity and 100% specificity at the adequate threshold (**Fig. 2D**). A cutoff of 41.7% yielded 95.5% sensitivity and 100% specificity at the poor adherence threshold (**Fig. 2E**); and a cutoff of 13.2% yielded 100% sensitivity and 82.6% specificity at the perfect threshold (**Fig. 2F**).

LOOCV accuracy at the adequate threshold was 96.7%, with 93.3% sensitivity and 100% specificity (cutoff range = 17.8% – 18.6%). At the poor threshold, LOOCV yielded 90.0% accuracy, 90.9% sensitivity, and 87.5% specificity (cutoff range = 39.6% – 52.2%). At the perfect threshold, LOOCV yielded 83.3% accuracy, 85.7% sensitivity, and 82.6% specificity (cutoff range = 11.3% – 13.6%).

### REACTR enables lateral flow detection of TFV-DP in spiked buffer and can be tuned to distinguish clinically relevant concentrations

We translated REACTR from fluorescence to LFA readout by exchanging the FAM-quencher for a FAM-biotin reporter that can be visualized on a commercial LFA test strip. Darker LFA test lines — indicated by higher signal to background ratio (**SBR**) values — reflect the concentration of uncleaved FAM–biotin reporters and correlate with higher concentrations of TFV-DP. We characterized key factors to tune the SBR at clinically relevant TFV-DP concentrations. Specifically, we examined the effect of nucleotide (**dNTP**) concentration, incubation time, Cas12a concentration, template length, and biotin reporter concentrations.

dNTP incorporation is in direct competition with the nucleotide analog drug of interest, so we tuned dNTP concentrations to make the assay responsive to clinically relevant TFV-DP concentrations (while maintaining a fixed dNTP: template: primer ratio to avoid limiting reagent conditions). Lower dNTP concentrations required greater incubation time to distinguish between no drug and no RT controls (**Fig 3A, S3**). We chose 141.5 nM dNTP because it provided the best differentiation between TFV-DP concentrations within the clinically relevant range at a 30 minute endpoint (**Fig 3B**).

**Fig. 3:**
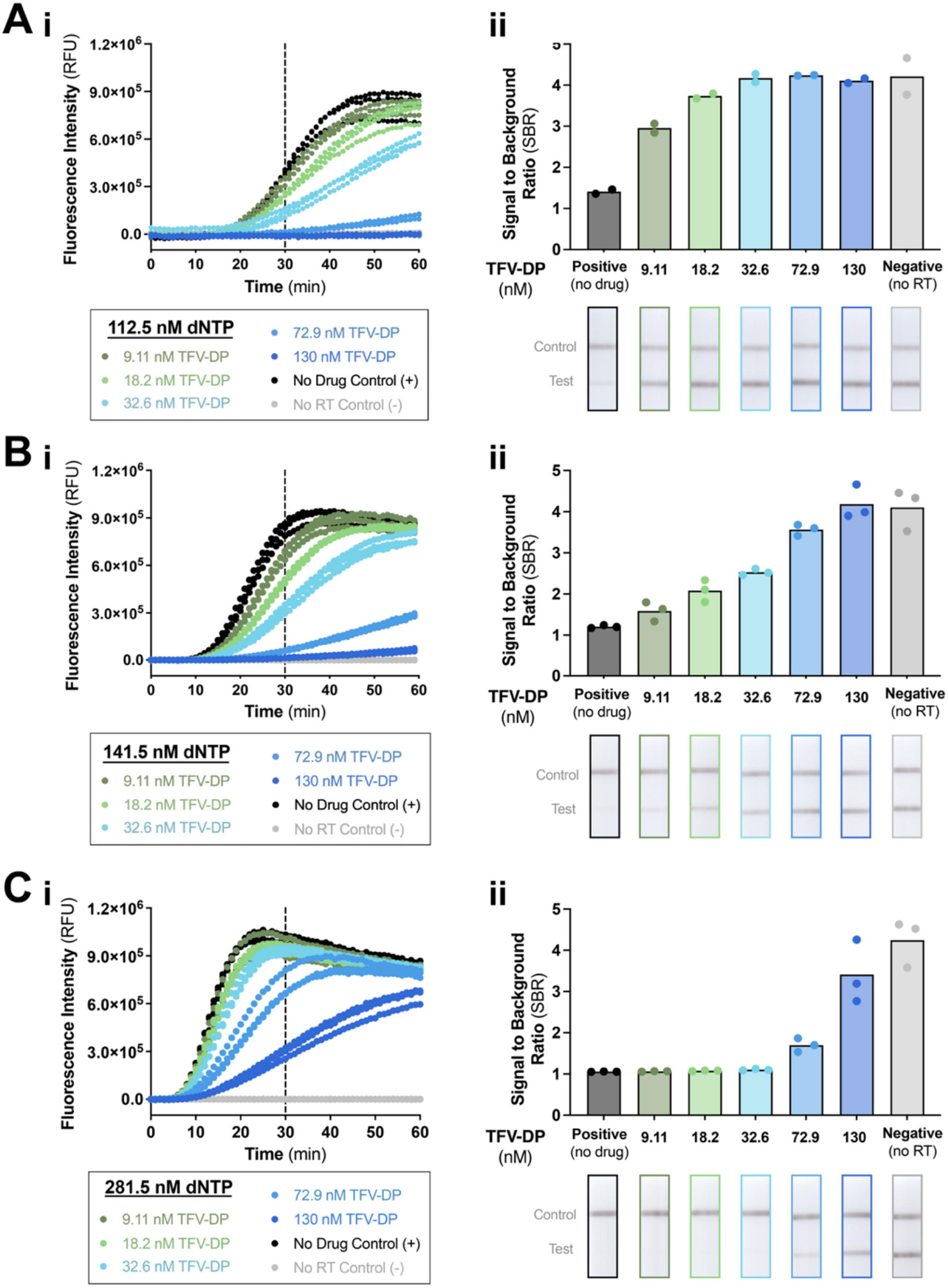
REACTR-LFA was optimized to differentiate clinically relevant TFV-DP concentrations by modifying nucleotide concentration in the reaction. Real-time fluorescence curves (i) and corresponding REACTR-LFA SBR at a 30-min endpoint (ii) with (**A**) 112.5nM, (**B**) 141.5nM, or (**C**) 281.5nM dNTPs in the reaction (n = 2 technical replicates for A and n = 3 technical replicates for B/C). Nucleotide concentration was varied while keeping a fixed 50:1:10 dNTP: DNA template: primer ratio. Vertical dashed lines indicate the 30-min endpoint for LFA readout.

We also optimized Cas12a concentrations (**Fig S4**), template length (**Fig S5A**), and FAM-biotin reporter concentrations (**Fig S5B**) to enable assay sensitivity and speed for adequate signal differentiation at spiked TFV-DP. Optimized REACTR-LFA buffer conditions were 25 nM Cas12a, 2.81 nM of 80nt TTTA template, 141.5 nM dNTP, and 2.50 nM FAM-biotin reporters with a 30-minute incubation time.

### REACTR-LFA measures clinically relevant TFV-DP concentrations in DBS

We developed a simple DBS sample preparation workflow that involves: (1) vortexing the DBS punch in water to release intracellular drug from RBCs, (2) proteinase digestion followed by heat inactivation of proteases, and (3) a mini centrifuge spin to pellet denatured proteins (**Fig 4A**).

**Fig. 4:**
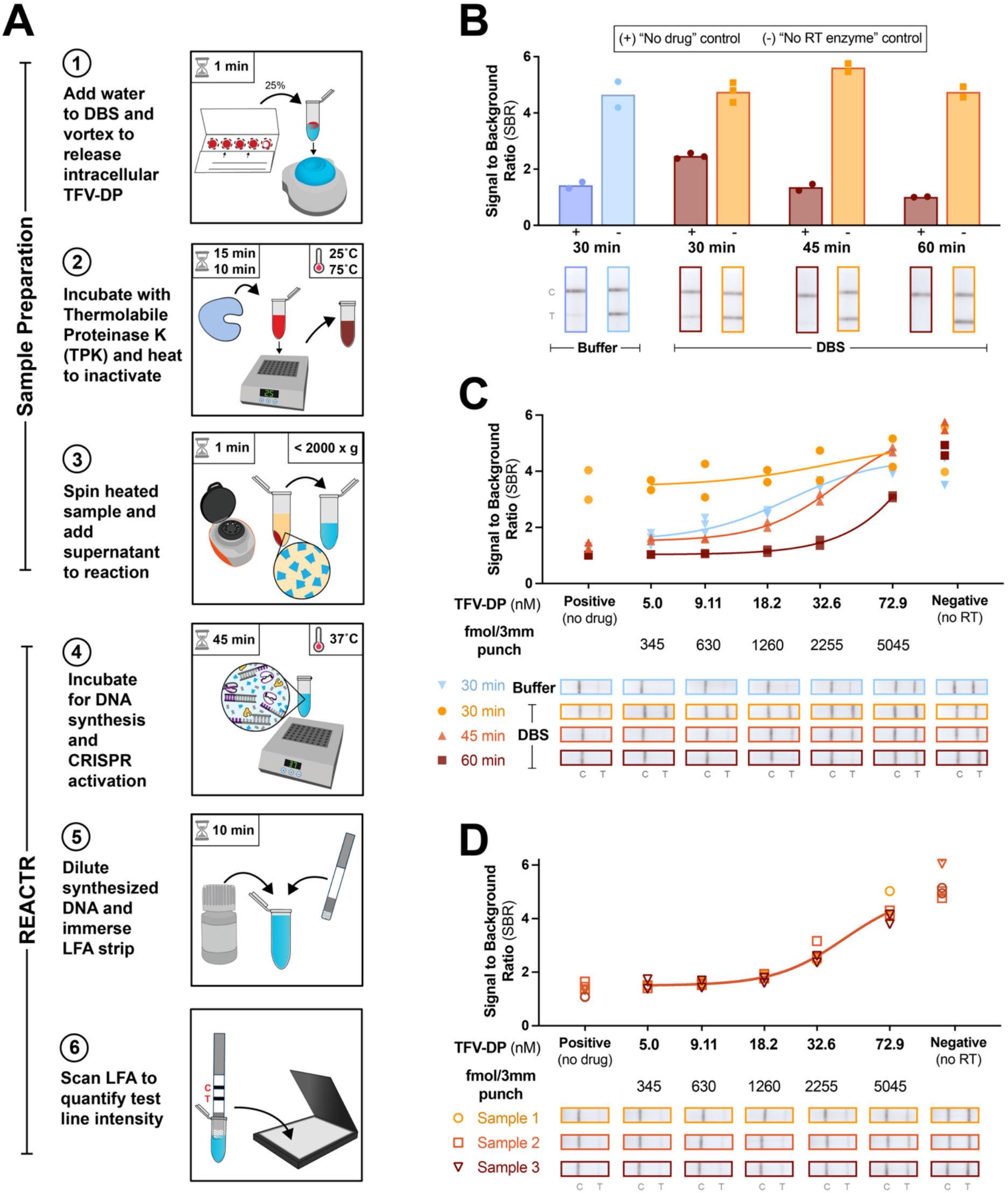
REACTR-LFA distinguishes clinically relevant TFV-DP concentrations in DBS. (**A**) Sample preparation used readily available reagents and equipment and took < 2 hours. (**B**) REACTR-LFA required ≥ 45 min to clearly distinguish controls in DBS, compared to 30 min in buffer (n = 2 technical replicates). (**C**) 45-min assay incubation time provided the best distinction between different TFV-DP concentrations spiked into DBS and most closely matched the optimized buffer conditions (n = 2 technical replicates for DBS, n = 3 technical replicates for buffer). **(D)** REACTR-LFA results with TFV-DP spiked in DBS were reproducible across three independent blood samples (n = 2 technical replicates each).

A 30 minute incubation resulted in higher baseline signals in DBS than in buffer, likely due to remaining non-specific enzyme inhibition after our relatively simple sample preparation method. Increasing incubation time reduced the background signal in no drug controls in DBS from SBR = 2.47 ± 0.10 at 30 minutes to 1.36 ± 0.16 at 45 minute and SBR = 1.01 ± 0.01 at 60 minutes, comparable to buffer (SBR = 1.43 ± 0.16) (**Fig 4B**). We chose a 45-minute incubation for speed and a clearer distinction between spiked concentrations (**Fig 4C**). Results were consistent across three independent blood samples (**Fig 4D**). The LoD of REACTR-LFA was 21.0 nM TFV-DP (1450 fmol/punch) and the CV was 5.16%.

### REACTR-LFA selectively measures clinically relevant FTC-TP concentrations in DBS

The active metabolites of oral PrEP, TFV-DP and FTC-TP, indicate cumulative and recent drug exposure, respectively, so we designed REACTR to accurately measure both drugs. While TFV-DP is an adenine (**A**) analog and was detected with a DNA template that had a thymine (**T**) rich (TTTA) inhibition region, FTC-TP is a cytosine (**C**) analog and requires a guanine (**G**) rich template. We screened multiple G-rich DNA templates (**Table S1**) and found that GTGT repeats in the inhibition region produced the fastest and strongest signal with the greatest distinction between no drug and no RT controls (**Fig 5A, S6A**). We attribute these observed differences to RT template preferences (*59, 60*).

**Fig. 5:**
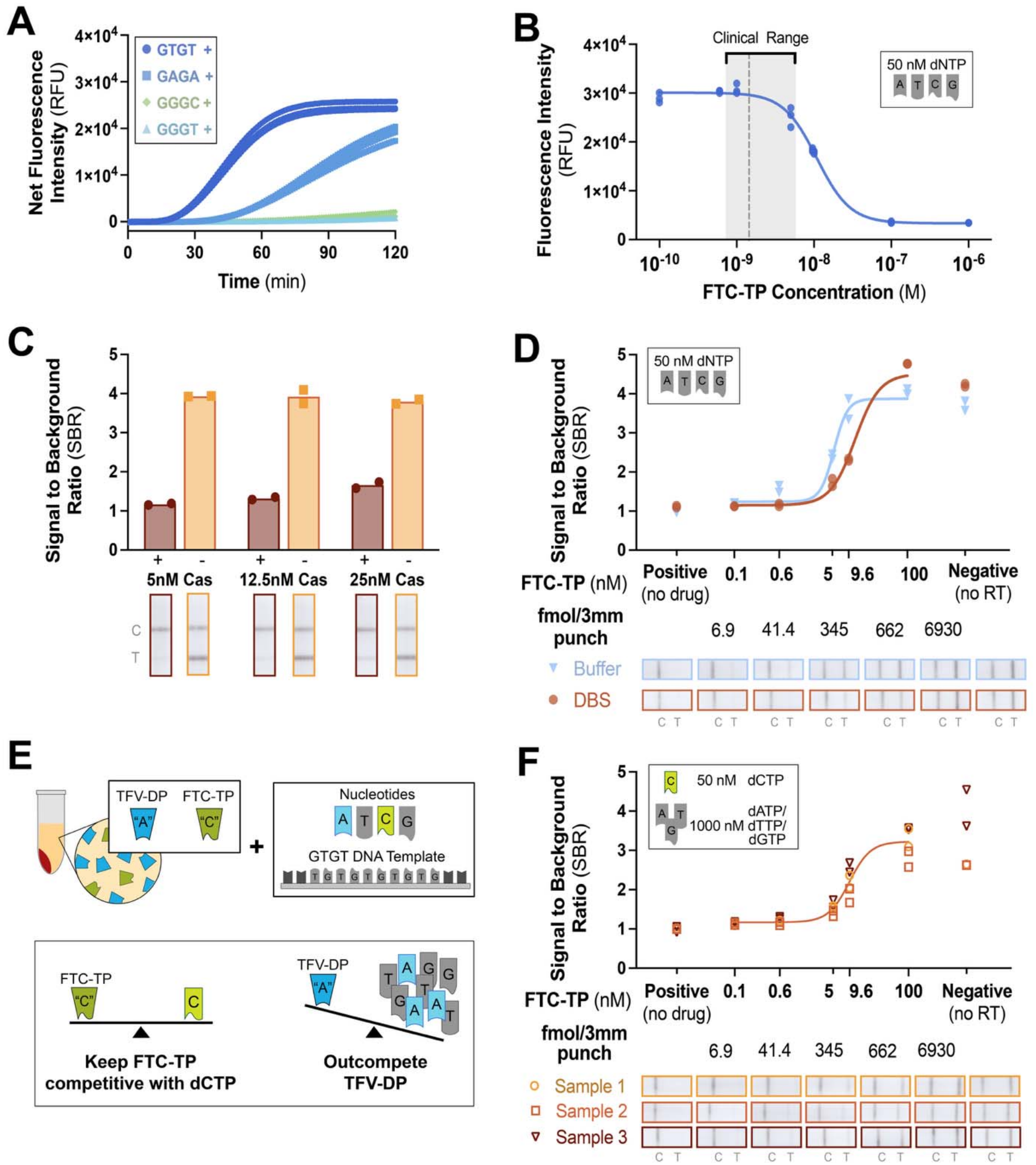
REACTR selectively detects clinically relevant concentrations of FTC-TP in buffer and DBS. (**A**) Screening guanine-rich DNA templates with varied repeat sequences showed the greatest signal from the “GTGT” template (n = 3 technical replicates). (**B**) FTC-TP spiked in buffer at 60 min (n = 3 technical replicates). Gray shaded region represents the 50 – 400 fmol/punch clinical range (Table 1), and the dashed line represents the quantifiable threshold (100 fmol/punch). (**C**) 5 nM Cas12-crRNA concentrations reduced background signal in no drug controls (SBR = 1.17 ± 0.028) compared to 12.5nM (1.32 ± 0.043) and 25nM (1.66 ± 0.109) (n = 2 technical replicates). **(D**) FTC-TP spiked in DBS were comparable to buffer at 60 min incubation times (n = 2 technical replicates). **(E)** Detection of clinically relevant FTC-TP concentrations (a cytosine analog) was maintained with low dCTP concentrations (50 nM), while TFV-DP was outcompeted by high dATP, dGTP, and dTTP concentrations (1000 nM). **(F)** With high background TFV-DP (65.2 nM), REACTR-LFA selectively measured FTC-TP across three independent blood samples (n = 2 technical replicates each).

FTC-TP concentrations in DBS among people receiving PrEP are typically ∼50 to 400 fmol/punch (0.72 to 5.78 nM), compared with ∼50 to 2000 fmol/punch (0.72 to 28.9 nM) for TFV-DP (*26*). We optimized REACTR to detect these lower FTC-TP concentrations by decreasing dNTP from 141.5 nM to 50 nM, GTGT template from 2.81 nM to 1 nM, and primer from 28.1 nM to 10 nM. To accommodate for slower DNA synthesis due to lower reagent concentrations, we increased REACTR analysis or incubation time to 60 minutes and saw that fluorescence REACTR measured clinically relevant FTC-TP concentrations spiked in buffer (**Fig 5B, S6B–C**). Cas12a–crRNA was also reduced to 5nM to minimize background signal in DBS (**Fig 5C**). Spiked FTC-TP in buffer and DBS were comparable under these conditions (**Fig 5D**).

Thymidine bases in the GTGT region and Poly(T) tail of the template could result in unwanted detection of co-administered TFV-DP, so we increased the concentrations of nucleotides that do not compete with FTC-TP (dATP, dGTP, and dTTP) to 1000 nM while maintaining dCTP at 50 nM (**Fig 5E**). We confirmed that high non-competing dNTP concentrations enable sensitive and selective FTC-TP measurement without interference from high TFV-DP concentrations (65.2 nM; 4500 fmol/punch) spiked into REACTR assays (**Fig S6D**). The reverse also held true: low dATP (141.5 nM) with high (1000 nM) concentrations of non-competing nucleotides (dCTP, dGTP, and dTTP) enabled selective TFV-DP measurement despite the presence of high FTC-TP concentrations (19.2 nM; 1330 fmol/punch) (**Fig S6E**).

Final FTC-TP conditions (1 nM GTGT template, 5 nM Cas12a-crRNA concentrations, 50 nM dCTP, 1000 nM non-competing dNTP, 60 minutes) selectively measured clinically relevant FTC-TP concentrations spiked in DBS from three independent blood samples (**Fig 5F, S7**). There were no significant difference between conditions with and without high TFV-DP concentrations (p = 0.12). The LoD of REACTR-LFA was 1.7 nM (117.2 fmol/punch) FTC-TP. The CV was 7.93 and 8.98% with and without the presence of TFV-DP, respectively.

### REACTR-LFA accurately distinguishes TFV-DP and FTC-TP exposure thresholds in PrEP clinical samples

Using the same 30 DBS samples as in **Fig 2C**, REACTR-LFA results correlated strongly with LC-MS/MS TFV-DP concentrations (Spearman ρ = 0.925, [95%CI: 0.843 to 0.965], p < 0.0001) (**Fig 6A**). Day-to-day variation was low across four days (CV = 1.31% in no drug controls and 4.39% in no RT controls) (**Fig S8A**). The correlation between REACTR-LFA and LC-MS/MS measurements were also consistent across all four days of testing (**Fig S8B**). Clinical data followed the trend of spiked TFV-DP in DBS, with a marginal leftward shift (**Fig S8C**).

**Fig. 6:**
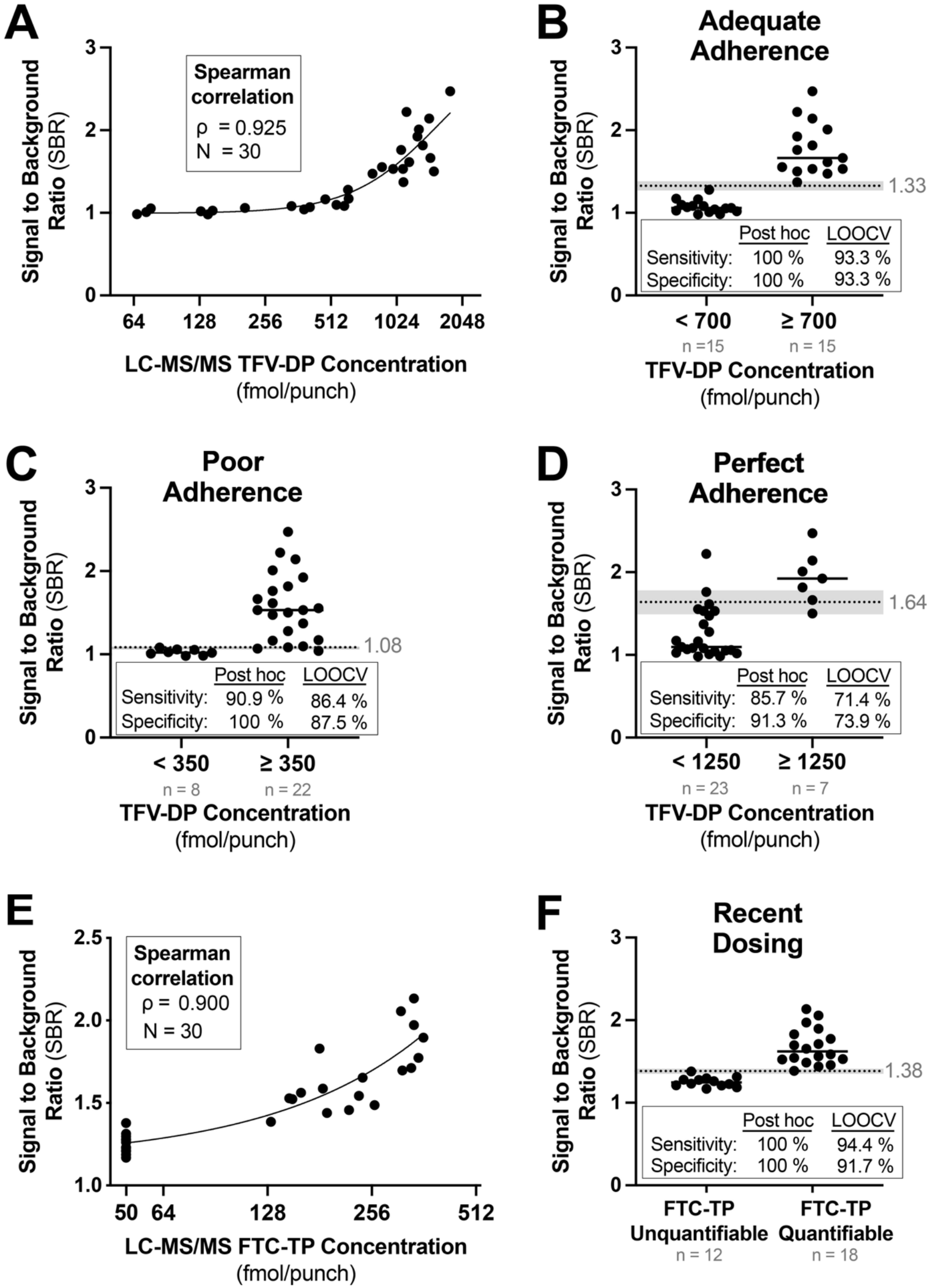
REACTR-LFA accurately indicates TFV-DP and FTC-TP concentrations in clinical samples. **(A)** LFA test line intensity (SBR values) correlated with LC-MS/MS TFV-DP concentrations from clinical DBS samples (N = 30). REACTR distinguished samples above steady state adherence benchmark concentrations for (**B**) adequate, (**C**) poor, and (**D**) perfect adherence. **(E)** SBR values correlated with LC-MS/MS FTC-TP concentrations for DBS samples (N = 30). (**F**) REACTR-LFA identified samples with quantifiable FTC-TP by LC-MS/MS, an indication of recent (48 – 72 hour) dosing. Dotted horizontal lines represent the respective post-hoc cutoff values, and the horizontal gray band represent the LOOCV cutoff range. Each point represents the mean of 2 technical replicates.

REACTR-LFA was optimized for the absence of a test line signal below the adequate adherence threshold. AUCs at the adequate, poor, and perfect adherence thresholds were 1.00, 0.977, and 0.925, respectively (**Fig S8D**). At SBR = 1.33, REACTR-LFA had 100% sensitivity and 100% specificity for the adequate adherence threshold (**Fig 6B**). At SBR = 1.08, REACTR-LFA had 90.9% sensitivity and 100% specificity for the poor adherence threshold (**Fig 6C**); and at SBR = 1.64, REACTR-LFA had 85.7% sensitivity and 91.3% specificity for the perfect threshold (**Fig 6D**).

LOOCV accuracy for REACTR-LFA TFV-DP yielded an accuracy of 93.3%, with 93.3% sensitivity and 93.3% specificity at distinguishing samples above the adequate adherence threshold (cutoff range = 1.27 – 1.38 SBR). For distinguishing samples above the poor adherence threshold, LOOCV yielded an accuracy of 86.7%, with 86.4% sensitivity and 87.5% specificity (cutoff range = 1.06 – 1.09 SBR). For distinguishing samples above the perfect adherence threshold, LOOCV yielded an accuracy of 73.3%, with 71.4% sensitivity and 73.9% specificity (cutoff range = 1.49 – 1.79 SBR).

REACTR-LFA measurements of FTC-TP in the same DBS samples also correlated strongly with LC-MS/MS measurements (Spearman ρ = 0.900, [95%CI: 0.795 – 0.953], p < 0.0001) (**Fig 6E**). DBS no drug controls were consistent across four separate days (CV = 2.39%) (**Fig S9A**), as were the correlations with LC-MS/MS (**Fig S9B**). Clinical data was again slightly shifted compared to spiked FTC-TP in DBS (**Fig S9C**). 12 out of 30 samples had LC-MS/MS FTC-TP concentrations below the lower limit of quantification (**LLOQ**) and were reported as 50 fmol/punch, consistent with LC-MS/MS analysis (*38*). Quantifiable LC-MS/MS FTC-TP concentrations (>100 fmol/punch) are interpreted as a marker of recent (48 – 72 hour) dosing, so we assessed REACTR’s ability to distinguish between quantifiable from unquantifiable samples. At a SBR = 1.38 cutoff, REACTR-LFA yielded an AUC of 1.00 with a 100% sensitivity and 100% specificity in identifying quantifiable FTC-TP in DBS samples (**Fig 6F, S9D**). LOOCV accuracy was 93.3%, with 94.4% sensitivity and 91.7% specificity (cutoff range = 1.35 – 1.41 SBR). **Table S2** summarizes REACTR performance and confidence intervals for both fluorescence and LFA readout.

### REACTR-LFA accurately characterizes cumulative and recent antiretroviral exposure

Combined TFV-DP and FTC-TP concentrations can be used to assess cumulative and recent antiretroviral drug exposure (**Fig 7A**) and can inform clinical recommendations for HIV prevention (**Fig 7B**). Compared to LC-MS/MS, REACTR-LFA correctly binned samples into minimal exposure (33.3%), detectable FTC-TP only (16.7%), adequate TFV-DP only (6.67%), and both adequate TFV-DP and detectable FTC-TP (43.3%) with 100% accuracy using post-hoc analysis (**Fig 7C-D**).

**Fig. 7:**
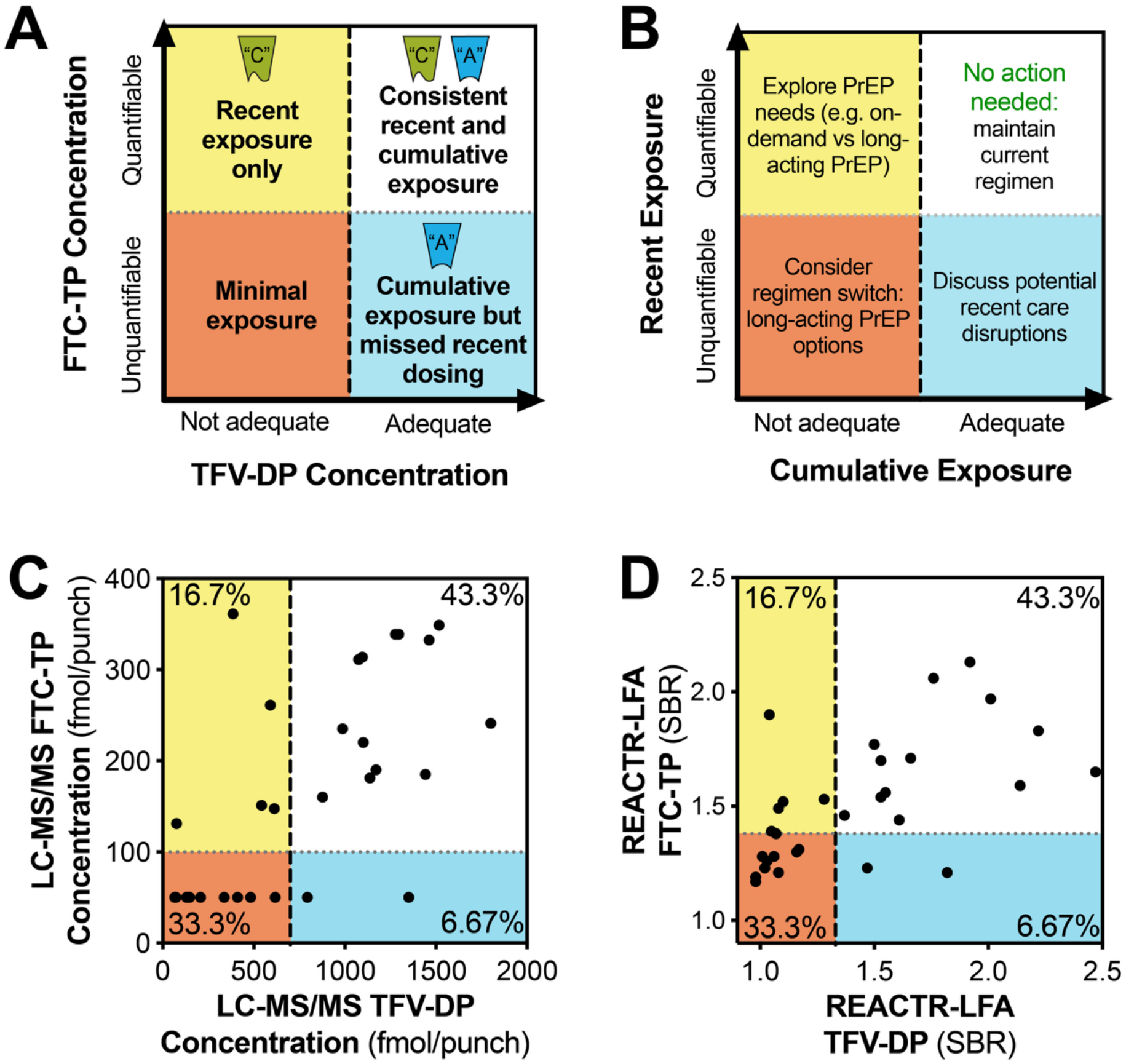
REACTR-LFA accurately categorizes cumulative and recent NRTI exposure in clinical samples compared to LC-MS/MS. (**A**) Comparing FTC-TP and TFV-DP concentrations indicate consistent and cumulative drug exposure (white), cumulative exposure but missed recent dosing (blue), recent exposure only (yellow), or minimal exposure (red). (**B**) Combined objective feedback on recent and cumulative drug exposures can provide actionable information to support targeted clinical interventions. (**C**) LC-MS/MS classified samples into the following groups: adequate TFV-DP and detectable FTC-TP (n = 13, white), detectable FTC-TP only (n = 5, yellow), adequate TFV-DP only (n = 2, blue), and minimal exposure (n = 10, red). Vertical dashed line indicates LC-MS/MS TFV-DP adequate threshold (700 fmol/punch), and horizontal dotted line indicates LC-MS/MS FTC-TP quantifiable threshold (100 fmol/punch). (**D**) REACTR-LFA correctly categorized samples in the same groups using TFV-DP SBR = 1.33 and FTC-TP SBR = 1.38.

### REACTR uses readily available equipment and inexpensive DNA synthesis reagents

REACTR offers a lower cost and more accessible alternative to LC-MS/MS while also providing the same information about cumulative and recent HIV medication exposure. REACTR can measure both TFV-DP and FTC-TP from a single DBS punch using equipment common in clinical laboratories (fluorescence reader, benchtop centrifuge, vortex, and heat block) including district, provincial, and national labs in many high-burden HIV settings (*61*). The cost of goods to measure one NRTI per replicate is $1.76 USD for the fluorescence assay and $3.79 USD for the LFA assay at our current small-batch scale (**Table S3**). Key cost drivers include the HIV-RT ($1.00 USD), Thermolabile Proteinase K (**TPK**) ($0.63 USD), and for LFA, the test strip ($2.10 USD). Decreasing HIV-RT (**Fig S10A**) and TPK (**Fig S10B**) concentrations do not significantly impact REACTR fluorescence in DBS, suggesting room to decrease reaction costs without compromising speed or sensitivity. REACTR’s low cost and modest equipment needs highlight its potential for use in low-income settings.

## DISCUSSION

Here we demonstrate that the REACTR enzymatic assay accurately measures NRTIs that indicate cumulative and recent HIV drug exposure compared to gold standard LC-MS/MS. We achieved sensitivity to TFV-DP and FTC-TP clinical ranges and specificity without cross-reactivity from co-administered drugs by tuning template sequences, reagent concentrations, and assay incubation times. In 30 clinical DBS samples from the Women TDF Benchmark Study, REACTR-LFA showed excellent correlation with LC-MS/MS and accurately classified samples according to TFV-DP and FTC-TP pharmacokinetic thresholds that indicate cumulative (6 – 8 weeks) or recent (48 – 72 hours) drug exposure, respectively.

While REACTR-LFA represents a significant step towards more accessible monitoring of TFV-DP and FTC-TP, our study has limitations. REACTR measurements for spiked DBS samples were shifted relative to LC-MS/MS measurements in clinical samples, which we attribute to differences in elution methods. We eluted DBS samples entirely in water for REACTR, whereas LC-MS/MS extracted samples with 70:30 methanol: water (*26*). LC-MS/MS nucleotide analog concentrations vary based on extraction methods with higher water proportions yielding increased drug concentrations (*26*), so future comparisons will employ the same water-only extraction method to minimize confounding factors. In addition, while we used LOOCV to assess the stability of thresholds across different simulated training data sets, this work does not evaluate the performance of the thresholds on an independent clinical sample data set. Thus, future work will employ *a priori* thresholds to validate REACTR across multiple unique sets of clinical samples.

REACTR-LFA requires fewer steps and instruments than LC-MS/MS and prior enzymatic assays for therapeutic drug monitoring but currently requires a scanner and image-processing software for analysis, which would be challenging to implement in point of care settings. Future efforts will include validating REACTR-LFA with a portable, low-cost reader for an integrated semi-quantitative readout (*62*). Additionally, while one 7 mm DBS spot was used to test both TFV-DP and FTC-TP REACTR clinical samples with two replicates each, the readout was not multiplexed. Future work will harness CRISPR multiplexing and multi-test lines available on LFAs to integrate TFV-DP and FTC-TP readout on one test strip to decrease cost and improve usability.

This work focused on measuring TFV-DP in TDF-containing regimens but not newer tenofovir alafenamide (**TAF**)-containing regimens that are being deployed in high-income settings. TAF has the same active metabolite as TDF but accumulates in blood at ∼10-fold lower concentrations and thus requires greater blood volume for LC-MS/MS quantification (two 7mm DBS punches for TAF vs one 3mm DBS punch for TDF) (*26, 37, 65*). Follow up work will optimize REACTR assay conditions and sample preparation to measure TFV-DP at clinically relevant concentrations for TAF-containing regimens.

Our expansion of the REACTR platform for measuring TFV-DP and FTC-TP with fluorescence and LFA readout has the potential to improve access to HIV drug concentration testing. Our results demonstrate the feasibility of using REACTR to determine cumulative and recent drug exposure to TDF-based regimens, which could support clinical trial result interpretation and enable targeted interventions in routine clinical care. HIV drug concentrations also predict the risk of viremia and drug resistance among people living with HIV (*29, 38, 66*). South Africa recently added reflex drug concentration testing to their national guidelines to triage HIV drug resistance testing and inform adherence counselling (*67, 68*). REACTR’s low cost, fast turnaround time, and compatibility with readily available equipment in clinical laboratories that already perform viral load testing could enable routine use for reflex drug concentration testing after virologic failure. REACTR also has the potential to be deployed directly in clinics where enhanced adherence counselling might take place, including in low-resource settings where HIV is endemic. With further validation, REACTR could be readily implemented in clinical laboratories. Adoption in low-resource, point-of-care settings would necessitate simplified sample preparation and readout for REACTR-LFA.

REACTR can also be adapted to other nucleotide analogs where there is a need for therapeutic drug monitoring (*51, 63*). For example, REACTR might enable rapid and user-friendly adherence monitoring for long-acting oral nucleotide reverse transcriptase translocation inhibitors like once-monthly alimatravir, in phase 3 trials (NCT07044297) for HIV prevention, and once-weekly islatravir, in phase 3 trials (with lenacapavir) for HIV treatment (*15, 69*). Furthermore, REACTR, and enzyme activity assays for therapeutic drug monitoring, have the potential to be adapted to other emerging drug formulations and polymerase inhibitors used to treat diseases beyond HIV.

## MATERIALS/METHODS

### REACTR Assay

REACTR reaction buffer contained 50 mM pH 8 Tris-HCl (77-86-1, Sigma-Aldrich), 50 mM Potassium Chloride (**KCl**) (60142-100 ML-F, Sigma-Aldrich), 15 mM Magnesium Chloride (**MgCl2**) (7786-30-3, Sigma-Aldrich), 7 mM dithiothreitol (**DTT**) (3483-12-3, Sigma-Aldrich), and 0.06% Triton X-100 (9036-19-5, Sigma-Aldrich) diluted in nuclease-free water. All assays included no drug and no RT controls.

Reaction conditions were adapted from previously described methods (*53, 54*). 30 µL of master mix contained 18 µL of DNA synthesis reagents, 10 µL of the Cas12-crRNA complex, and 2 µL of HIV-RT enzyme, to which 10 µL of drug dilution was added. DNA synthesis reagents contained 1 – 5.63 nM DNA template, 50 – 1000 nM dNTPs (N0447L, New England Biolabs), 10 – 56.3 nM primer, and reporter in REACTR buffer. Oligonucleotide sequences (Integrated DNA Technologies) are detailed in **Table S1**.

The Cas-12a-crRNA complex was incubated at 25°C for 15 minutes and contained 100 nM *L.b.* Cas12a (M0653T, New England Biolabs) and 100 nM crRNA (Integrated DNA Technologies) diluted to a final concentration ranging from 2.5 – 250 nM in nuclease-free water (AM9937, Fisher Scientific) and REACTR buffer. All reactions contained a final concentration of 25 nM Cas12a and 25 nM crRNA unless otherwise stated. HIV-RT enzyme (LS05009, Worthington Biochemical) was diluted in REACTR buffer for a final concentration of 2.12 units per reaction.

In spiked buffer experiments, final concentrations ranging from 5.0 – 130 nM TFV-DP (TRC-T018525, LGC Standards) and 0.1 – 100 nM FTC-TP (TRC-E525075, LGC Standards) were diluted in nuclease-free water (see *Clinical Range for Nucleotide Analogs*).

Estimated REACTR assay reagent and material costs are provided in **Table S3**.

### DNA Template Design

We designed repeating sequences in the DNA template inhibition region **(Fig 1A(i), Table S1)** to enrich for each nucleotide analog, minimize secondary structure, and maximize RT synthesis speed. For TFV-DP (adenosine analog), we chose a repeating TTTA sequence at for 80, 140, and 200 nt lengths. For FTC-TP (cytidine analog), we tested 80 nt repeating GTGT, GAGA, GGGT, and GGGC sequences. Primer and Cas binding regions were conserved across all templates.

### Clinical Ranges for Nucleotide Analogs

Spiked DBS and blood controls were from a combination of independent donors not receiving antiretroviral drugs or purchased pooled blood (HUMANWBK2-0000411, BioIVT). Clinical ranges (**Table 1**) were determined from LC-MS/MS measurements in 3 mm DBS punches from directly observed therapy trials among people receiving PrEP and have been validated in multiple clinical studies including the Women TDF Benchmark Study (*24–26*). FTC-TP ranges were also informed by other publications quantifying or simulating concentrations in DBS (*36, 38, 64, 65*). Referenced LC-MS/MS concentrations were obtained using a 70% methanol: 30% water extraction method (*38, 66*). All LC-MS/MS values were blinded when testing clinical samples with REACTR. Concentration in fmol/punch (*67*) was converted to molar concentration in REACTR using **Equations S1-2** and **Table S4**.

### Dried Blood Spots (DBS) Sample Preparation

7 mm DBS punches were eluted with nuclease free water, vortexed for 1 min, and combined with TPK (P8111L, New England Biolabs) at a concentration of 25% blood and 10% TPK prior to addition to the REACTR assay. Volumes were calculated assuming that Whatman™ 903 Proteinsaver cards have a storage capacity of 23.5uL of whole blood in a 7 mm punch (*73*). DBS eluate was incubated at 25°C for 15 min, heat inactivated at 75°C for 10 minutes, and centrifuged for 2 minutes to pellet proteinaceous material (**Fig 4A**). For each replicate, 10µL of supernatant was added to 30 µL of REACTR master mix for a final blood concentration of 6.25% in the reaction.

### Real Time Fluorescence REACTR Detection

FAM-quencher reporter (Integrated DNA Technologies) at a final concentration of 500 nM was added to the master mix. Reactions were incubated for 60 minutes at 37°C and fluorescence measurements were taken every 60 seconds on a microplate reader (SpectraMax iD3, Molecular Devices) using flat-bottom polystyrene nonbinding surface 96-well plates (3650, Corning) or in a thermal cycler (Bio-Rad CFX96 Touch Real-Time PCR Detection System) using 96-well armadillo PCR plates (Thermo Scientific, AB2396).

### Endpoint Lateral Flow REACTR Detection

FAM–biotin reporter (Integrated DNA Technologies) at a final concentration of 2.5 nM was added to the master mix. Reactions were incubated at 37°C on a heat block in 0.2 mL PCR tube strips for 45 minutes (unless otherwise stated), then quenched with 120 µL PCRD dilutant buffer (PCRD FLEX Extraction Buffer, Abingdon Health).

PCRD Flex lateral flow dipsticks (Abingdon Health) were aligned using a custom 3D printed spacer (*68*), immersed in diluted reactions for 10 min, and immediately scanned (600dpi TIF file) on a flatbed scanner (CanoScan LiDE300, Canon) without image processing.

### Lateral Flow Capture Line Image Analysis

Test line intensity was quantified using a custom MATLAB program (R2024_b, MathWorks) ((*68*), adapted from (*69*)). Images were cropped (250 x 70 pixels) and converted to grayscale, inverted, and pixel intensities were averaged across strip width to determine a mean intensity profile across the strip length. The control line was the highest peak between 1 – 60 pixels, and the test line was the peak within a 20-pixel window centered 45 pixels from the control peak (or the mean intensity of the test window if no peak was found). Background was the mean of the maximum and minimum intensities between the control and test line regions. SBR was calculated by dividing the test line by background signal.

### Study Design and Ethics

Clinical samples were from the Women TDF Benchmark study (NCT05057858) — an open-label, randomized, three-arm, directly observed therapy study. Non-pregnant cisgender women at low risk for HIV acquisition were randomly assigned to receive TDF/FTC PrEP dosing schedules to differentiate between poor (2 doses/week), adequate (4 doses/week), and perfect (7 doses/week) dosing. The parent study was approved by the NIH Division of AIDS Prevention Science Review Committee (DAIDS-ES ID 38807), the University of Washington Human Subjects Ethical Committee (STUDY00011136), and the Scientific and Ethics Review Committee of the Kenya Medical Research Institute (protocol 4137).

This secondary analysis used stored, de-identified DBS. LC-MS/MS was quantified at the Colorado Antiviral Pharmacology Lab. A subset of 30 DBS from 27 participants were tested with REACTR across 3 – 4 days; 24 participants contributed one DBS specimen each and three contributed two each. Sample order was randomized, and operators were blinded to LC-MS/MS concentrations throughout REACTR testing, image acquisition, and signal quantification. Receiver Operating Curve (**ROC**) analyses were conducted after LC-MS/MS measurements were available.

### Data Analysis and Statistical Methods

Enzyme inhibition curves were generated in GraphPad Prism 10 using four-parameter nonlinear regression on fluorescence or SBR values at designated timepoints on a Log10 x-axis. Fluorescence was baseline subtracted to the no RT control, and when applicable, normalized to the average of no drug and no RT controls. CVs are the mean across all drug concentrations or controls for 3 independent replicates (each the mean of 3 technical replicates).

LoD for fluorescence was the drug concentration interpolated at the mean of the no drug control minus 3 standard deviations (**SD**), using calibration curves from 3 independent blood samples. LoD for LFA was the drug concentration interpolated at the mean of the no drug control plus 3 SD, using calibration curves from 3 independent blood samples.

REACTR vs LC-MS/MS correlation graphs were plotted on a Log2 x-axis and fit with four-parameter nonlinear regression curves. Spearman’s rank correlation was used because some clinical samples fell outside the linear range of the enzyme inhibition curve.

ROC analysis used established TFV-DP thresholds (350, 700, 1250 fmol/punch) and the detectable thresholds for FTC-TP (100 fmol/punch) for 70:30 LC-MS/MS extraction (*26*). Chosen cutoffs maximized Youden’s J = sensitivity + specificity – 1. LOOCV was performed using a custom program (*68*). Each sample was classified using the cutoff that maximized Youden’s J for the other n – 1 samples.

### List of Supplementary Materials

Fig. S1 to S10.

Tables S1 to S4.

Equations S1 to S2.

## Data Availability

All code, data, and files are available online at

https://doi.org/10.5281/zenodo.24180339

## Acknowledgments

We are grateful for Lucas Ellison and Lane Bushman for their support with DBS sample shipping and clinical sample information.

## Funding

Washington Entrepreneurial Research Evaluation and Commercialization Hub (WE-REACH) (AOO)

Arnold and Mabel Beckman Foundation (AOO)

National Institutes of Health grant 1R01AI195093 (AOO)

Shurl and Kay Curci Foundation Ph.D. Scholars program (CHL)

## Author contributions

Conceptualization: AOO, MMC, CHL, WAC

Methodology: CHL, WAC, MMC, AOO, MAS, CC

Investigation: CHL, WAC, MMC, RER, CR

Visualization: CHL, WAC, AOO

Funding acquisition: AOO, MMC

Project administration: AOO, CHL, WAC, MMC

Supervision: AOO, MMC, KKM, PLA

Writing – original draft: CHL, WAC, AOO

Writing – review & editing: CHL, WAC, AOO, MMC, PLA

## Competing interests

AOO: patent filed for related enzymatic assay work for measuring reverse transcriptase inhibitors (PCT/US2020/037609).

CHL, MMC, MAS, CR, and AOO: patent filed for work integrating CRISPR enzymes and reporters to enzymatic assays to measure reverse transcriptase inhibitors (PCT/US2026/043172).

AOO is a co-founder and the Chief Executive Officer of Ireti Biosciences, a University of Washington spinout company that develops enzymatic HIV drug level tests. RER is also a co-founder of Ireti Biosciences. The company was not involved in the funding, data, or manuscript. Ireti Biosciences does not currently hold a license to either application but intends to seek one.

PLA: patent filed method for determining medication adherence and taggants therefor (USA 18/175,418).

PLA has research contracts with Gilead and Merck, paid to his institution.

## Data and materials availability

All code, data, and files are available in our Zenodo repository (*68*).

## Notes

### Author Declarations

The NIH Division of AIDS Prevention Science Review Committee (DAIDS-ES ID 38807) gave ethical approval of the parent study. The Human Subjects Ethical Committee (STUDY00011136) at the University of Washington gave ethical approval of the parent study. The Scientific and Ethics Review Committee of the Kenya Medical Research Institute (protocol 4137) gave ethical approval of the parent study. This secondary analysis used stored, de-identified samples from the parent study.

