## Supplemental Information for "Rapid and Minimally Instrumented Enzymatic Assay for Measuring Cumulative and Recent HIV Drug Exposure"

Corresponding author: Ayokunle Olanrewaju, [ayokunle@uw.edu](mailto:ayokunle@uw.edu)

### Table S1. REACTR Assay DNA Sequences. All sequences are written 5’ to 3’.

| **Name** | **Sequence** |
| --- | --- |
| 80 nt TTTA | TTTTTTTTTT TTTG ATGATGTGAAGGTGTTGTCG TTTA TTTA TTTA TTTA TTTA TTT CTATCTTTCCTCTTAATTCGACG |
| 140 nt TTTA | TTTTTTTTTT TTTG ATGATGTGAAGGTGTTGTCG TTTA TTTA TTTA TTTA TTTA TTTA TTTA TTTA TTTA TTTA TTTA TTTA TTTA TTTA TTTA TTTA TTTA TTTA TTTA TTTA TTT CTATCTTTCCTCTTAATTCGACG |
| 200 nt TTTA | TTTTTTTTTT TTTG ATGATGTGAAGGTGTTGTCG TTTA TTTA TTTA TTTA TTTA TTTA TTTA TTTA TTTA TTTA TTTA TTTA TTTA TTTA TTTA TTTA TTTA TTTA TTTA TTTA TTTA TTTA TTTA TTTA TTTA TTTA TTTA TTTA TTTA TTTA TTTA TTTA TTTA TTTA TTTA TTT CTATCTTTCCTCTTAATTCGACG |
| 80 nt GTGT | TTTTTTTTTT TTTG ATGATGTGAAGGTGTTGTCG GTGT GTGT GTGT GTGT GTGT GTG CTATCTTTCCTCTTAATTCGACG |
| 80 nt GAGA | TTTTTTTTTT TTTG ATGATGTGAAGGTGTTGTCG GAGA GAGA GAGA GAGA GAGA GAG CTATCTTTCCTCTTAATTCGACG |
| 80 nt GGGT | TTTTTTTTTT TTTG ATGATGTGAAGGTGTTGTCG GGGT GGGT GGGT GGGT GGGT GGG CTATCTTTCCTCTTAATTCGACG |
| 80 nt GGGC | TTTTTTTTTT TTTG ATGATGTGAAGGTGTTGTCG GGG GGGC GGGC GGGC GGGC GGG CTATCTTTCCTCTTAATTCGACG |
| DNA primer | CGTCGAATTAAGAGGAAAGATAG |
| crRNA recognition region | TACTACACTTCCACAACAGC |
| CRISPR Cas12a-crRNA oligo | ATGATGTGAAGGTGTTGTCG |
| crRNA | UAA UUU CUA CUA AGU GUA GAU AUG AUG UGA AGG UGU UGU CG |
| FAM-quencher reporter | /56-FAM/TTATT/3IABkFQ/ |
| FAM-biotin reporter | /56-FAM/TTATT/3Bio/ |

### Table S2. REACTR Clinical Sample Classification Summary

|  | **Spearman ρ [95% CI]** | **Adherence Threshold** (fmol/3mm punch) | **AUC**  **[95% CI]** | **REACTR Cutoff** | **Sensitivity**  **[95% CI]**  (%) | **Specificity**  **[95% CI]**  (%) |
| --- | --- | --- | --- | --- | --- | --- |
| **Fluorescence  TFV-DP (raw)** | -0.871 [-0.939 to -0.739]  P < 0.0001 | 350* | 0.949 [0.874 – 1.00] | < 226,646 RFU | 90.9 [72.2 – 98.4] | 87.5 [52.9 – 99.4] |
|  |  | 700^†^ | 0.964 [0.909 – 1.00] | < 158,700 RFU | 80.0 [54.8 – 93.0] | 100 [79.6 – 100] |
|  |  | 1250^‡^ | 0.907 [0.797 – 1.00] | < 129,150 RFU | 100 [64.6 – 100] | 87.0 [67.9 – 95.5] |
| **Fluorescence  TFV-DP (normalized)** | -0.897 [-0.951 to -0.789]  P < 0.0001 | 350* | 0.977 [0.928 – 1.00] | < 41.7 % | 95.5 [78.2 – 99.8] | 100 [67.6 – 100] |
|  |  | 700^†^ | 0.991 [0.968 – 1.00] | < 18.1 % | 93.3 [70.2 – 99.7] | 100 [79.6 – 100] |
|  |  | 1250^‡^ | 0.907 [0.798 – 1.00] | < 13.2 % | 100 [64.6 – 100] | 82.6 [62.9 – 93.0] |
| **LFA  TFV-DP** | 0.925 [0.843 – 0.965]  P < 0.0001 | 350* | 0.977 [0.933 – 1.00] | > 1.08 SBR | 90.9 [72.2 – 98.4] | 100 [67.6 – 100] |
|  |  | 700^†^ | 1.00 [1.00 – 1.00] | > 1.33 SBR | 100 [79.6 – 100] | 100 [79.6 – 100] |
|  |  | 1250^‡^ | 0.925 [0.827 – 1.00] | > 1.64 SBR | 85.7 [48.7 – 99.3] | 91.3 [73.2 – 98.5] |
| **LFA  FTC-TP** | 0.900 [0.795 – 0.953]  P < 0.0001 | Detectable (>100)^§^ | 1.00 [1.00 – 1.00] | > 1.38 SBR | 100 [82.4 – 100] | 100 [75.8 – 100] |

^*^n = 22 above 350 fmol/3mm punch (poor adherence threshold ~ 2 doses/week). ^†^n = 15 above 700 fmol/3mm punch (adequate adherence threshold ~ 4 doses/week). ^‡^n = 7 above 1250 fmol/3mm punch (perfect adherence threshold ~ 7 doses/week). ^§^ n = 18 detectable above 100 fmol/3mm punch.

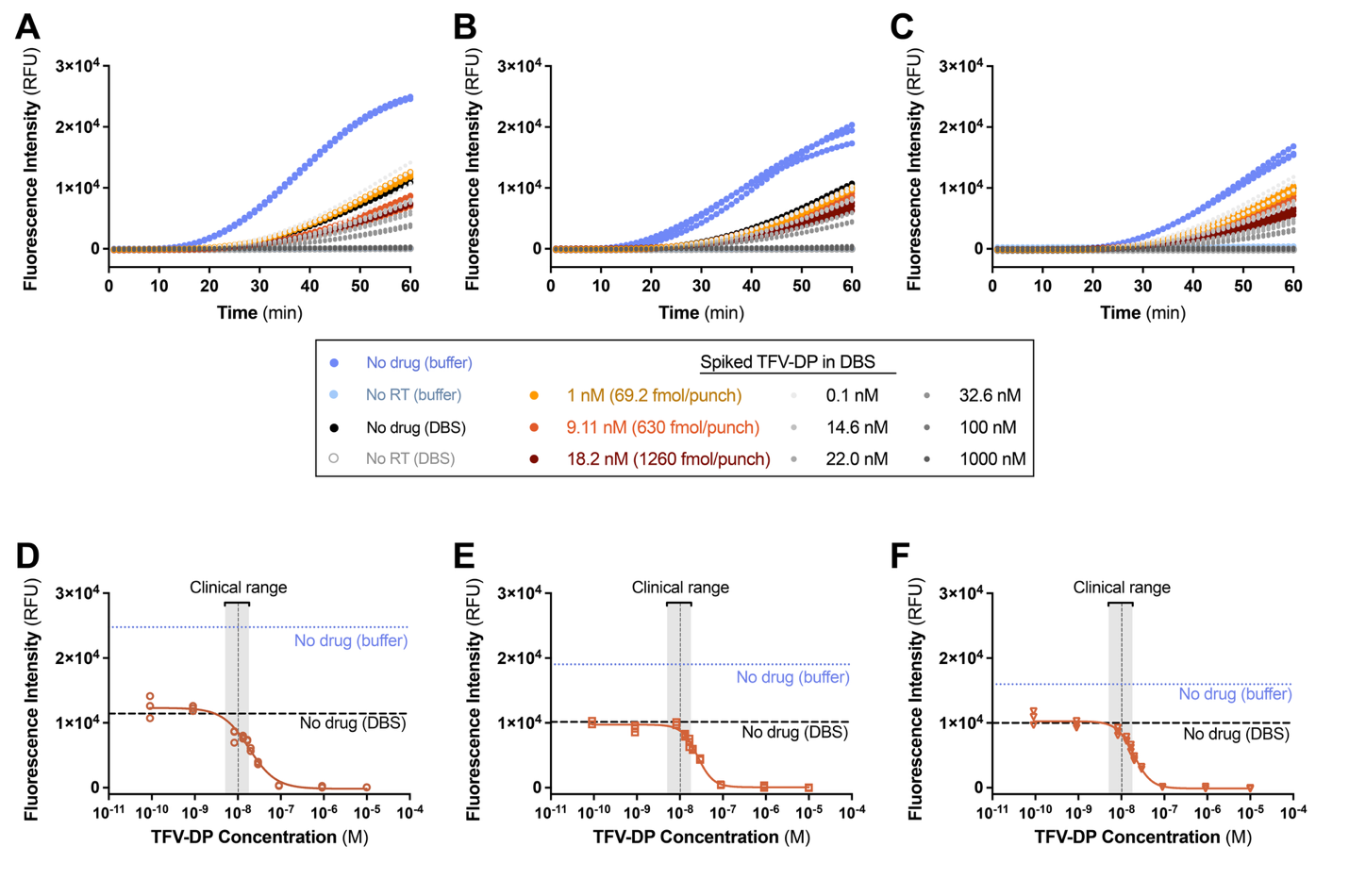

### Figure S1. **REACTR distinguishes between spiked TFV-DP concentrations in DBS at 60 minutes.** Expanded individual real-time REACTR fluorescence curves can distinguish between 0.1 – 1000 nM spiked TFV-DP concentrations in DBS for (A) Sample 1, (B) Sample 2, and (C) Sample 3. We included no drug (positive) controls, and no RT enzyme (negative) controls in both, buffer and DBS from pooled blood obtained from donors not taking antiretrovirals (n = 3 technical replicates). Enzyme inhibition curves at a 60-minute reaction timepoint for (D) Sample 1, (E) Sample 2, and (F) Sample 3 showed low variability across 3 technical replicates. Mean buffer and DBS no drug controls at 60-minutes are represented as horizontal dotted and dashed lines, respectively.

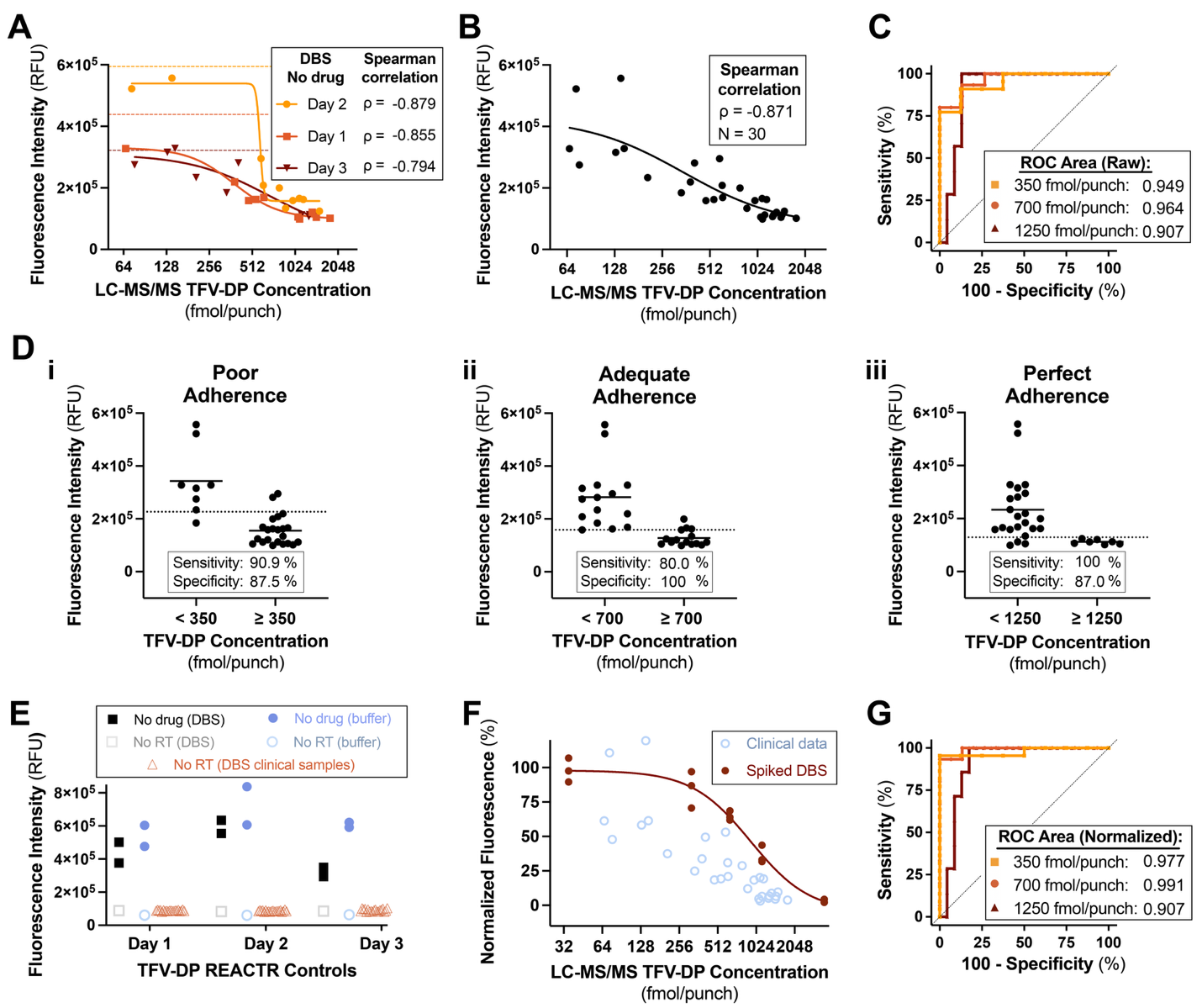
Figure S2. TFV-DP REACTR correlates with LC-MS/MS in 30 clinical samples from the Women TDF-FTC Benchmark Study. **(A)** Correlation between REACTR fluorescence values and LC-MS TFV-DP concentrations by day (n = 10 per day). Spearman correlation coefficients were ρ_day1_ = - 0.855, p_day1_ < 0.0029; ρ_day2_ = - 0.879, p_day1_ < 0.0016; and ρ_day3_ = - 0.794, p_day1_ < 0.0088. Points are fit with a nonlinear regression on a Log2 x-axis, and the dotted horizontal lines represent the respective mean fluorescence of the no drug controls per day**. (B)** Raw REACTR fluorescence values correlated with LC-MS/MS TFV-DP concentrations for clinical DBS samples (N = 30). Spearman correlation coefficient ρ = -0.871 [95%CI: -0.939 to -0.739], p < 0.0001. The x-axis is a Log2 scale, and each point represents the mean of 2 technical replicates. **(C)** Raw REACTR ROC curves and AUC for poor, adequate, and perfect adherence thresholds were 0.949 [95% CI: 0.874 to 1.00], 0.964 [95% CI: 0.909 to 1.00], and 0.907 [95% CI: 0.797 to 1.00], respectively. **(D)** Raw REACTR fluorescence values distinguishes above and below the following thresholds: (i) poor adherence (350 fmol/punch ~ 2 doses/week) with 90.0% sensitivity [95%CI: 72.2 – 98.4] and 87.5% specificity [95%CI: 52.9 – 99.4%] (2.27E5 RFU fluorescence threshold), (ii) adequate adherence (700 fmol/punch ~ 4 doses/week) with 80.0% sensitivity [95%CI: 54.8 – 93.0%] and 100.0% specificity [95%CI: 79.6 – 100%] (n = 15 in each group, 1.59E5 RFU fluorescence threshold), and (iii) perfect adherence (1250 fmol/punch ~ 7 doses/week) with 100.0% sensitivity (1.59E5 RFU fluorescence threshold). **(E)** Fluorescence intensity of DBS and buffer no drug/no RT controls by day. Each clinical DBS sample also was run with n = 2 no RT controls. Each point represents one replicate. **(F)** Normalized fluorescence intensity values of TFV-DP spiked DBS in three independent donors (from Fig 2B, Fig S1) overlayed with clinical DBS sample measurements (each point represents 2 technical replicates) show a slight right shift in spiked DBS. **(G)** Normalized REACTR ROC curves and AUC for poor, adequate, and perfect adherence thresholds were 0.977 [95%CI: 0.928 – 1.00], 0.991 [95%CI: 0.968 – 1.00], and 0.907 [95%CI: 0.798 – 1.00], respectively

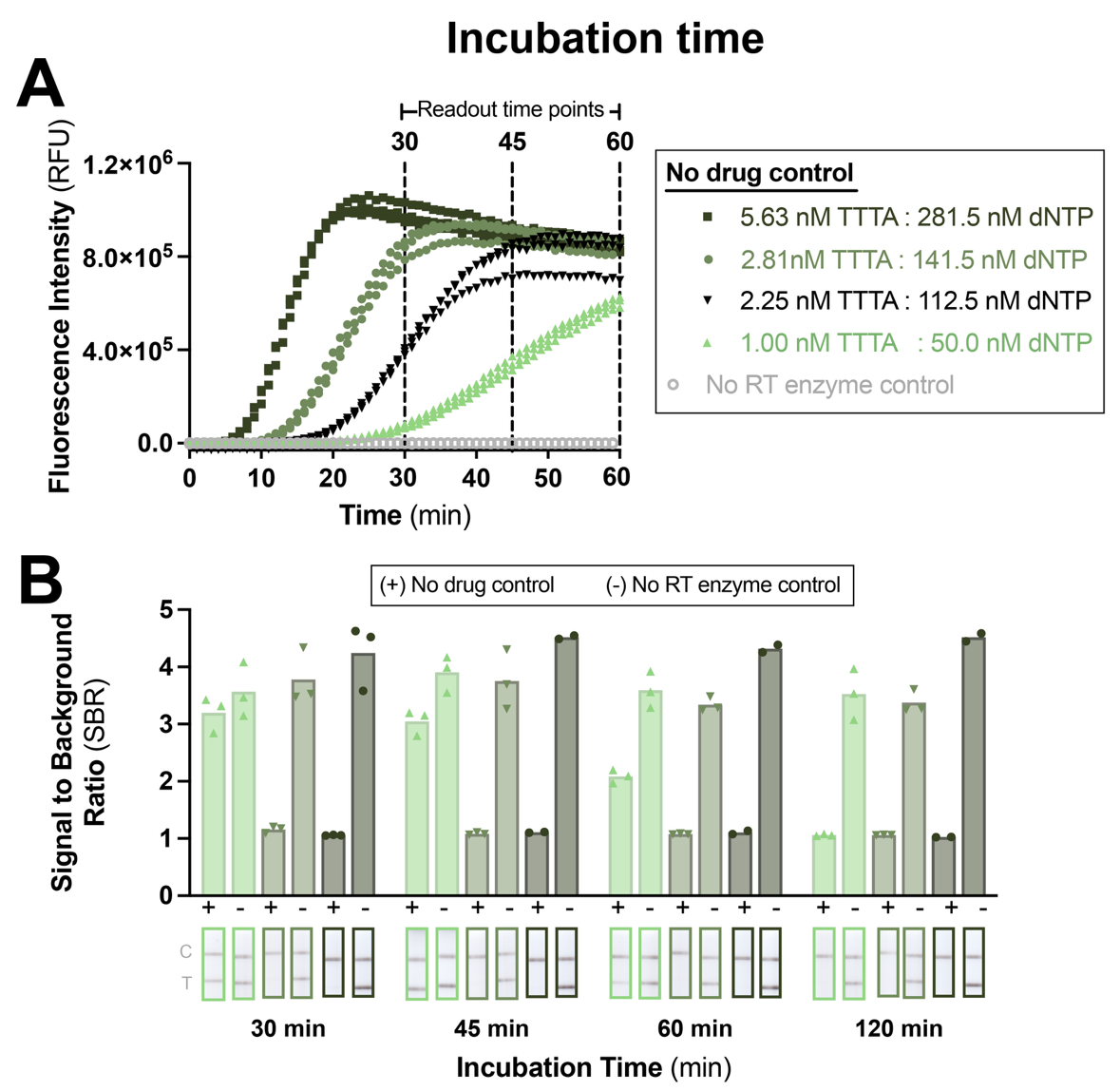

### Figure S3. Lower DNA synthesis reagent concentrations required greater incubation times for sufficient REACTR–LFA reporter cleavage. (A) 60-minute real-time REACTR fluorescence curves show that lower dNTP concentrations required greater incubation time to distinguish no drug controls from no RT controls. Threshold > 5E4 RFU: 50.0 nM dNTP (~23 minutes), 112.5 nM (~20 minutes), 141.5 nM dNTP (~11 minutes), 281.5 nM dNTP (~6 minutes). (B) At 30, 45, 60, and 120 minute readout time points, 50 nM dNTP was too slow for further investigation (requiring 120 minutes for sufficient cleavage to suppress no drug control SBR) while 141.5 and 281.5 nM dNTP conditions sufficiently distinguished between no drug and no RT controls within <30 minutes.

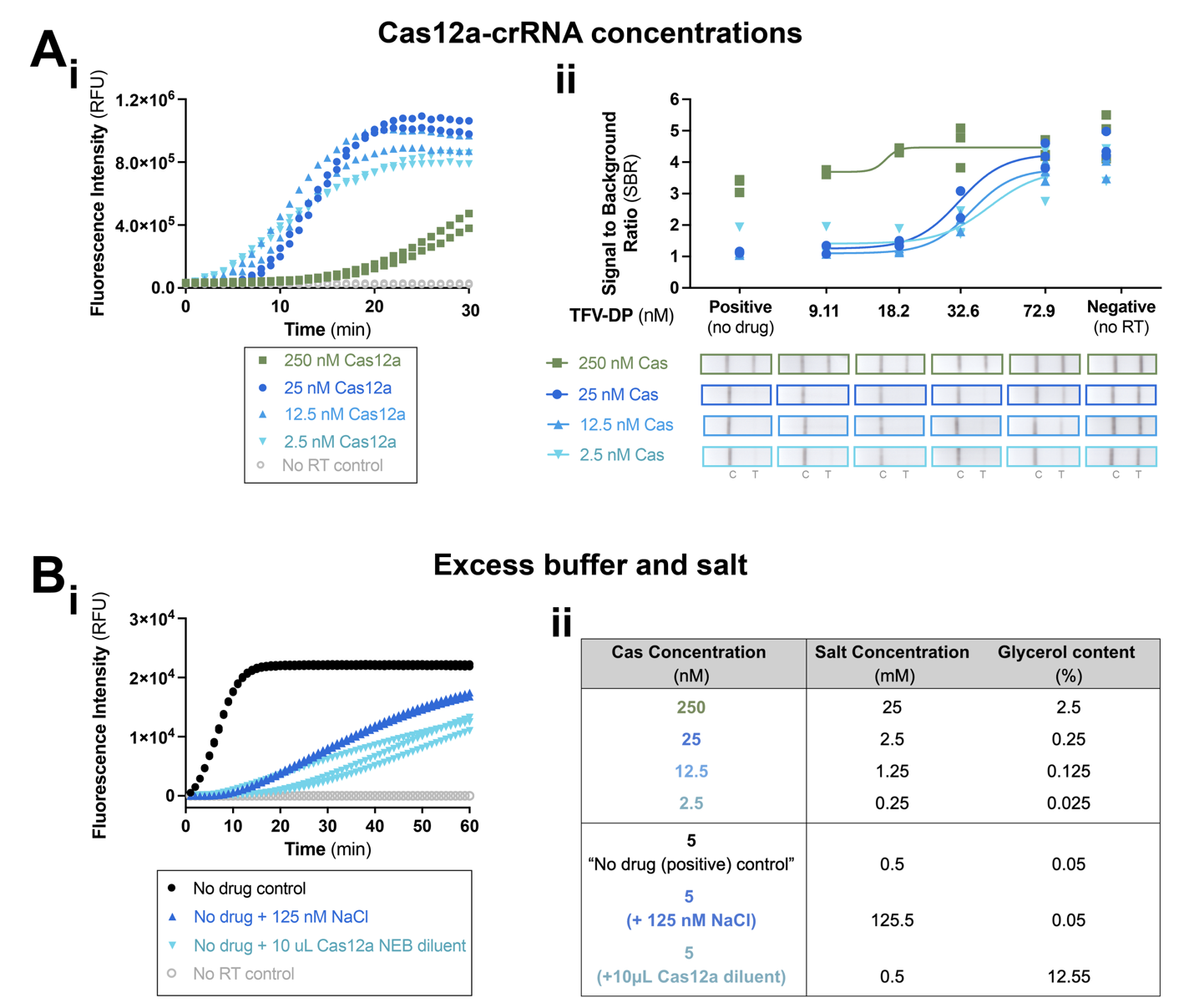
Figure S4. Cas12a-crRNA concentrations did not significantly shift REACTR signal differentiation at 30 minutes. One Cas12a-crRNA complex is activated by one DNA template strand containing the Cas activation region *(54, 71),* so maintaining at least a 1:1 template to Cas12a ratio ensures that Cas12a enzyme concentration is not a limiting factor. **(A(i))** 30-minute real-time REACTR fluorescence curves showed that excessive Cas12a concentrations (250 nM, operating at a 44x excess in comparison to the fixed 5.6 nM template concentrations) interferes with assay kinetics, demonstrated by a delayed (~12 min) liftoff time in comparison to 2.5 nM (~2 min), 12.5 nM (~2 min), and 25 nM (~6 min) Cas12a (Threshold > 5E4 RFU, n = 2 technical replicates). **(A(ii))** 2.5 – 25 nM Cas12a had comparable performance across clinically relevant concentrations in REACTR-LFA. Baseline signal in no drug controls was highest in 250 nM Cas12a (SBR = 3.29 ± 0.223) and similar for 2.5 nM (SBR = 1.37 ± 0.491), 12.5 nM (SBR = 1.07 ± 0.038), and 25 nM (SBR = 1.14 ± 0.028) (n = 2). **(B(i))** 30-minute real-time REACTR fluorescence curves demonstrated inhibition in no drug control distinction from Cas activation liftoff time (~3 minutes) with excess salt (125 nM NaCl, ~15 minutes) or additional NEB dilutant buffer (containing high glycerol**,** ~21 minutes) (Threshold > 5E3 RFU, n = 3). **(B(ii))** Salt (mM) and glycerol (%) content in a 40µL REACTR reaction.

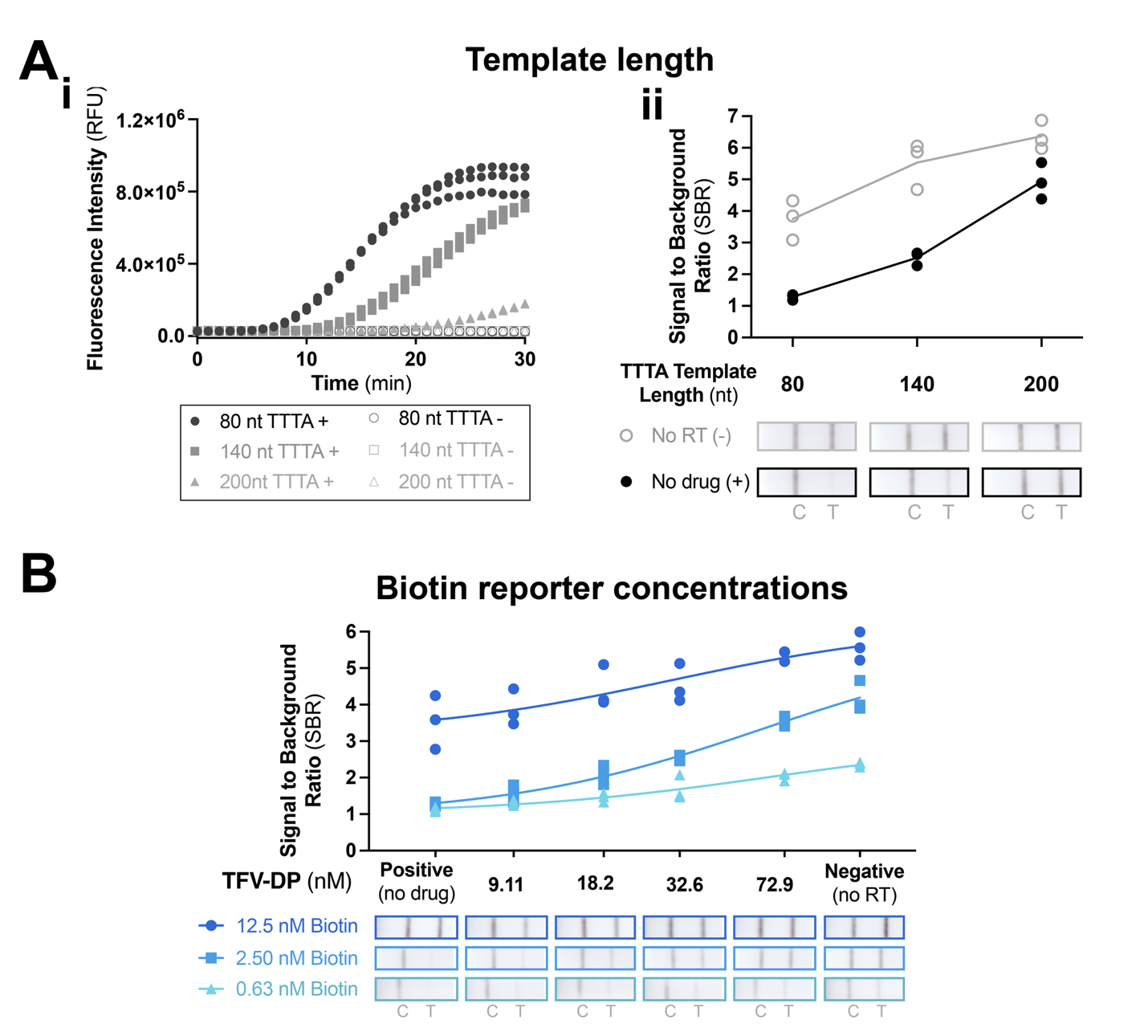
Figure S5. Shorter template lengths and a moderate biotin reporter concentration enabled greater REACTR–LFA signal differentiation while maintaining non-specific background signal. **(A(i))** 30-minute real-time REACTR fluorescence curves of no drug and no RT controls. Shorter template lengths had an earlier positive control liftoff time (threshold > 5E4 RFU): 80 nt (~7 minutes), 140 nt (~12 minutes), and 200 nt (~20 minutes) TTTA template (n = 3). **(A(ii))** At a REACTR-LFA 30-minute endpoint, the SBR range between no drug and no RT controls for 140 nt TTTA template length had the greatest difference (SBR difference = 3.01) compared to 80 nt (SBR difference = 2.47) and 200 nt (SBR difference = 1.43), but shorter template lengths reduced the number of base pairs (and therefore time necessary) for HIV-RT to synthesize dsDNA and reach the Cas activation site, enabling greater signal differentiation at earlier time points suitable for a test used in near-patient settings and positive control signal suppression: 80 nt no RT (SBR = 1.28 ± 0.089), 140 nt no RT (SBR = 2.52 ± 0.218), and 200 nt no RT (SBR = 4.93 ± 0.576**). (B)** Low (0.63 nM) FAM-biotin reporter concentrations reduced the test line signal range (SBR = 1.12 – 2.37) whereas high (12.5 nM) concentrations appeared too strongly (no drug control SBR = 3.54 ± 0.735). A 2.50 nM FAM-biotin preserved test line signal suppression at the no drug (positive) control (SBR = 1.27 ± 0.058).

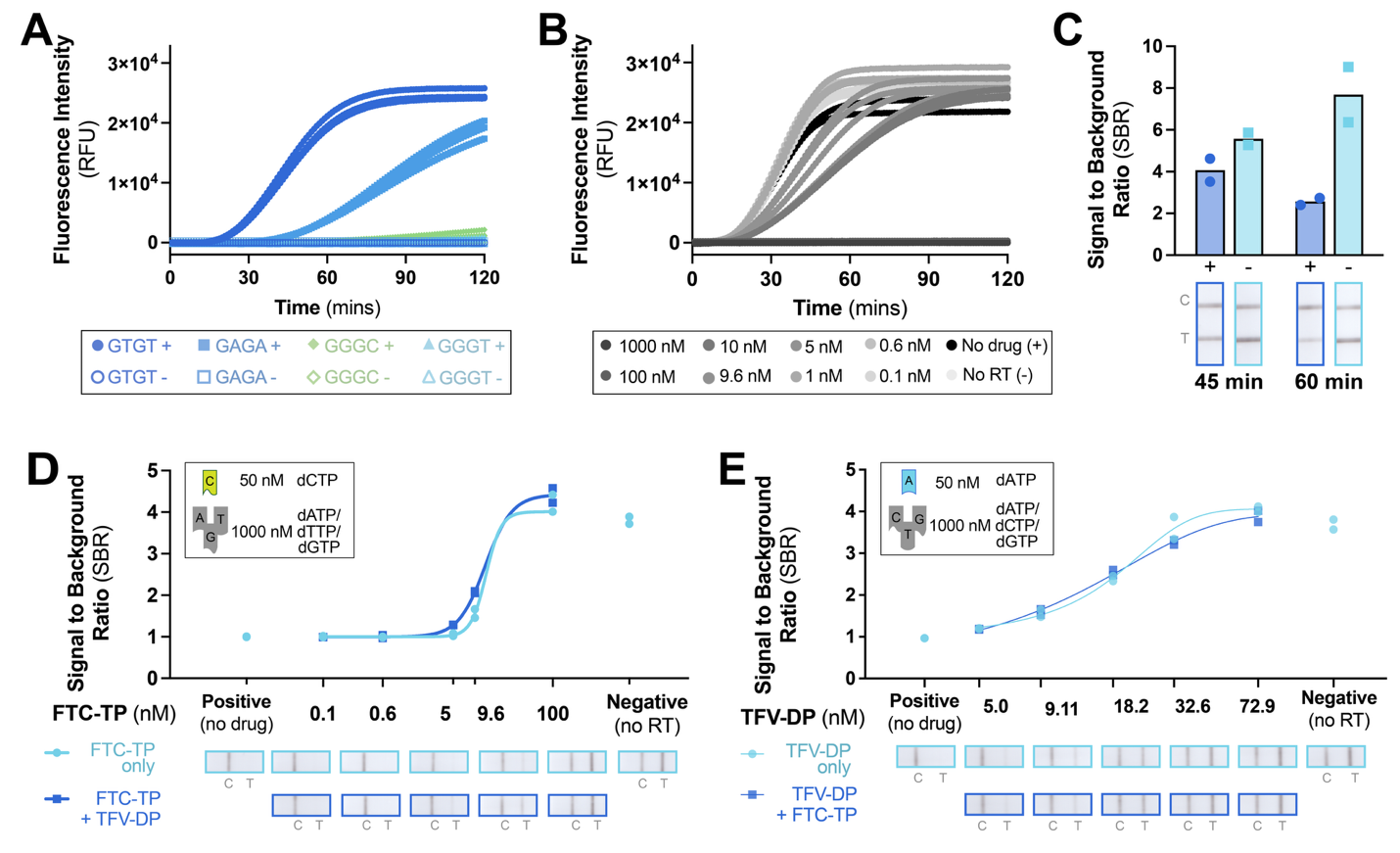
Figure S6. REACTR-LFA sensitively and selectively measures FTC-TP and TFV-DP independently in spiked buffer samples. **(A)** Screening guanine-rich DNA templates with varied repeat sequences had similar no RT controls at ~0 RFU and the GCGC and GGGT no drug controls were not distinguishable at 60 minutes (n = 3 technical replicates). **(B)** Real-time fluorescent REACTR curves with an 80 nt GTGT can distinguish between 0.1 – 1000 nM spiked FTC-TP concentrations in buffer. **(C)** REACTR-LFA required a longer incubation time to distinguish between SBR values of no drug and no RT controls (n = 2 technical replicates). **(D)** REACTR-LFA selectively measured FTC-TP spiked in buffer with and without spiked TFV-DP at a high-dose (65.2 nM, corresponding to 4500 fmol/punch). **(E)** REACTR-LFA selectively measured TFV-DP spiked in buffer with and without spiked FTC-TP at a high-dose (19.2 nM, corresponding to 1330 fmol/punch).

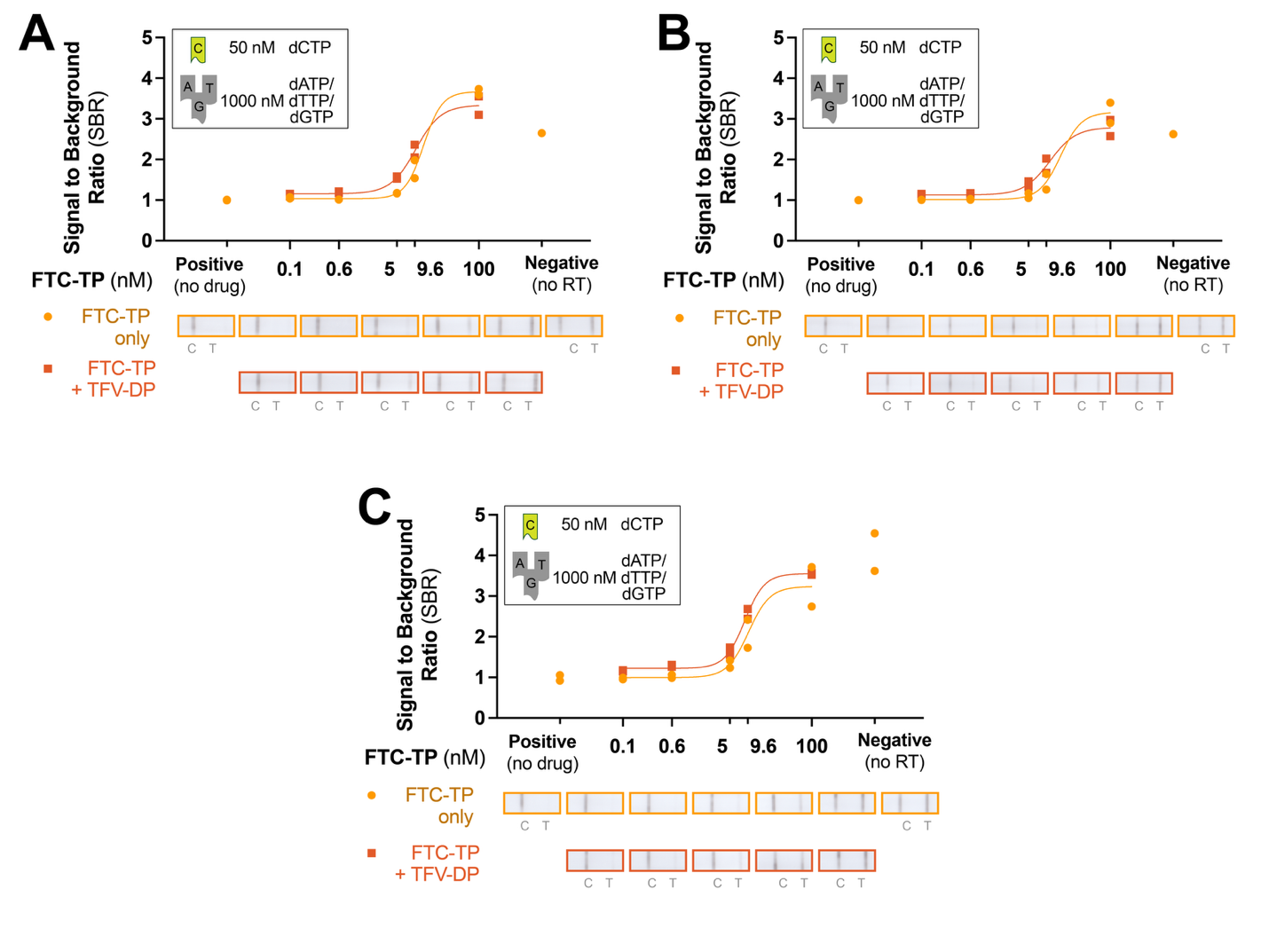

### Figure S7. REACTR-LFA selectively measures FTC-TP in spiked DBS samples. Detection of clinically relevant FTC-TP concentrations was maintained with low dCTP concentrations (50 nM), while clinically relevant concentrations of TFV-DP were outcompeted with high dATP, dGTP, and dTTP concentrations (1000 nM) and confirmed in three independent spiked DBS samples: (A) Sample 1, (B) Sample 2, and (C) Sample 3. All points represent one technical replicate. One no RT control replicate in sample 1 was defective (no LFA liquid uptake and no control line present) and was excluded.

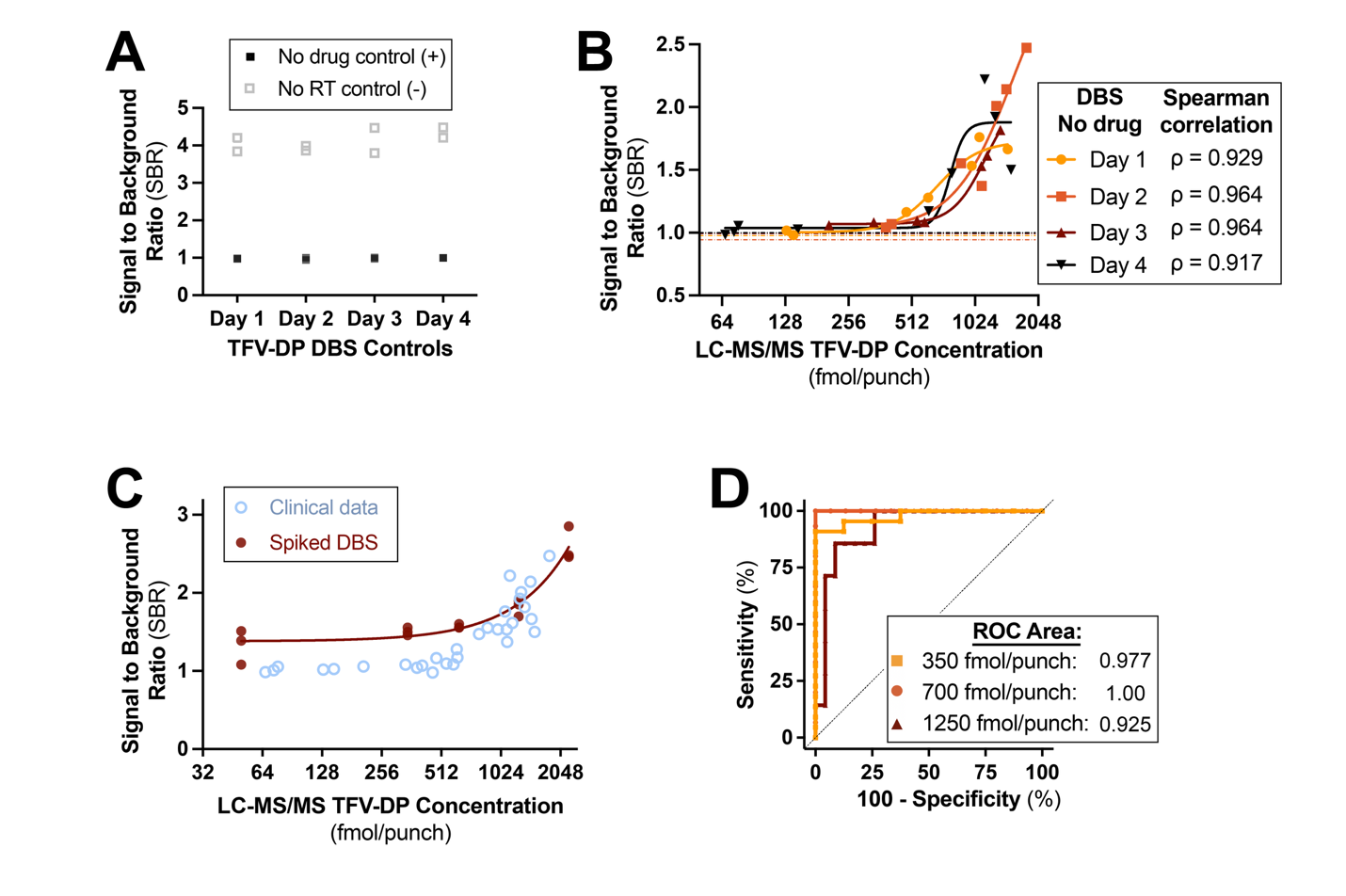

### Figure S8. TFV-DP REACTR–LFA correlates with LC-MS/MS in 30 clinical samples from the Women TDF-FTC Benchmark Study. (A) SBR values of DBS no drug and no RT controls by day. (B) REACTR-LFA correlated with LC-MS/MS TFV-DP concentrations for clinical DBS samples across four days (N=30). Spearman correlation coefficients were: ρ_day1_ = 0.929, p_day1_ < 0.0067; ρ_day2_ = 0.964, p_day1_ < 0.0028; ρ_day3_ = 0.964, p_day3_ < 0.0028; and ρ_day4_ = 0.8917, p_day1_ < 0.0013. Points were fit with a nonlinear regression on a Log2 x-axis, and the dotted horizontal lines represent the mean fluorescence of DBS no drug controls. (C) REACTR-LFA SBR values of TFV-DP spiked DBS in three independent donors (from Fig 4D) overlayed with clinical DBS sample measurements (each point represents 2 technical replicates) show a slight right shift in spiked DBS. (D) REACTR-LFA ROC curves and AUC for poor, adequate, and perfect adherence thresholds were 0.977 [95%CI: 0.933 – 1.00], 1.00 [95%CI: 1.00 – 1.00], and 0.925 [95%CI: 0.827 – 1.00], respectively.

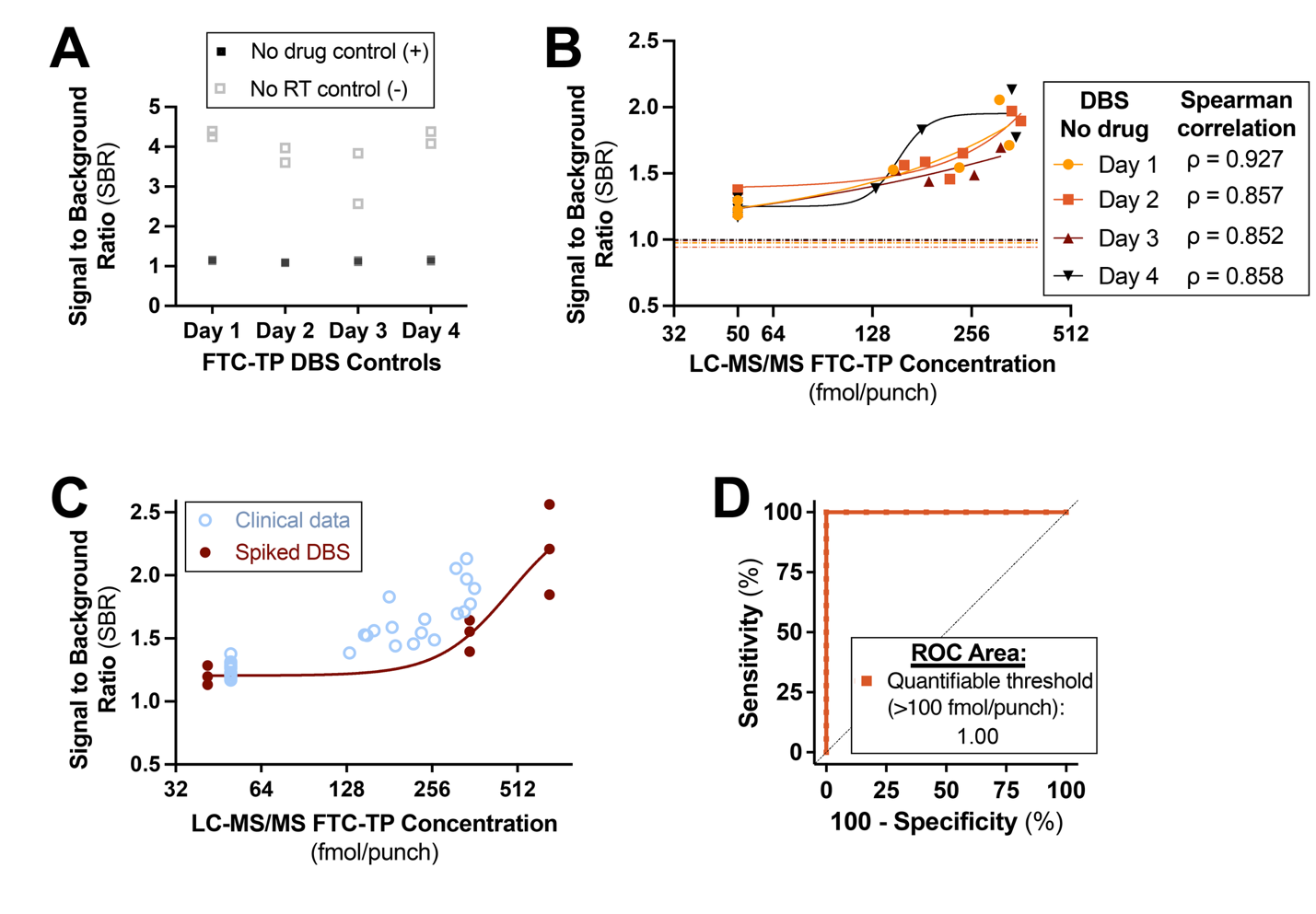

### Figure S9. FTC-TP REACTR–LFA correlates with LC-MS/MS in 30 clinical samples from the Women TDF-FTC Benchmark Study. (A) SBR values of DBS no drug and no RT controls by day. (B) REACTR-LFA correlated with LC-MS/MS FTC-TP concentrations for clinical DBS samples across four days (N = 30). Spearman correlation coefficients were: ρ_day1_ = 0.927, p_day1_ < 0.0095; ρ_day2_ = 0.857, p_day1_ < 0.0238; ρ_day3_ = 0.852, p_day3_ < 0.0286; and ρ_day4_ = 0.858, p_day1_ < 0.0066. Points were fit with a nonlinear regression on a Log2 x-axis, and the dotted horizontal lines represent the mean fluorescence of DBS no drug controls. (C) SBR values of TFV-DP spiked DBS in three independent donors (from Fig 5F) overlayed with clinical DBS sample measurements (each point represents 2 technical replicates) show a slight right shift in spiked DBS. (D) ROC curve for a detectable (>100 fmol/punch) threshold with an AUC of 1.00 [95%CI: 1.00 – 1.00] at a SBR = 1.38 cutoff.

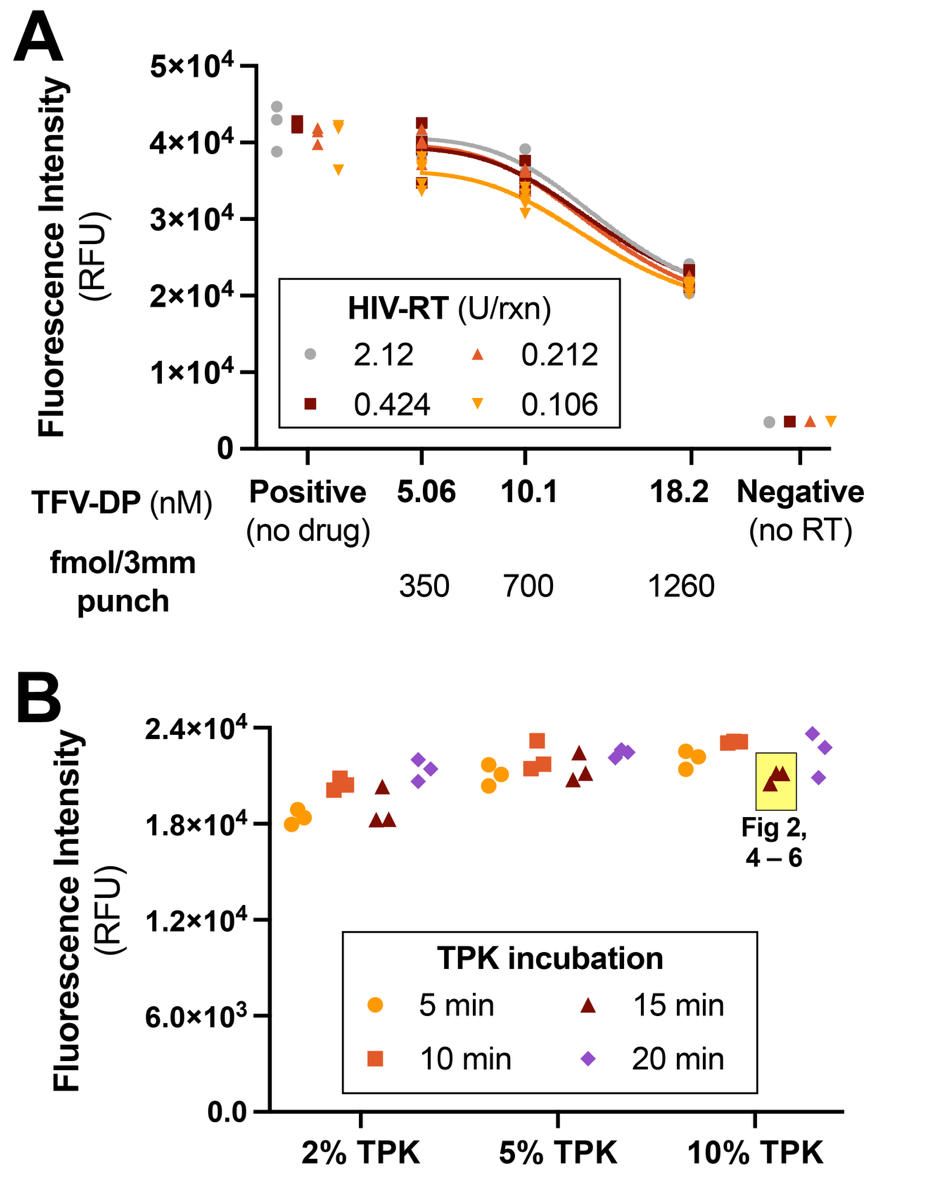

### Figure S10. REACTR has the potential to run at lower HIV-RT and TPK enzyme concentrations. (A) Lower HIV-RT concentrations are not significantly different from the original 2.12 U/rxn for REACTR fluorescence values in spiked DBS when comparing clinically relevant TFV-DP concentrations (n = 5), no drug (n = 3), and no RT (n = 2). (B) Lower TPK concentrations (2 and 5%) with various incubation times (5 – 20 mins) and a higher deactivation temperature (95˚C) may yield similar REACTR fluorescence no drug controls (n = 3) in spiked DBS which can decrease sample preparation time and expensive reagent volumes.

### Table S3. Estimated REACTR Assay Reagent and Material Costs. 40µL REACTR reaction with small-batch purchasing as of September 2025. One REACTR replicate measures one analyte at a time.

| **Reagent** | **Supplier** | **Catalog Number** | Volume of reagent stock per replicate (µL/rxn) | Cost per reaction  (USD) |
| --- | --- | --- | --- | --- |
| 80nt DNA template | IDT |  | 0.0004 | 9.60E-05 |
| dNTP | NEB | N0447L | 0.002 | 6.62E-04 |
| RT Primer | IDT |  | 0.0004 | 3.45E-08 |
| Thermolabile Proteinase K | NEB | P8111L | 1.00 | 0.63 |
| crRNA | IDT |  | 0.01 | 0.01 |
| Cas12a | NEB | M0653T | 0.002 | 0.03 |
| Reverse Transcriptase | Worthington | LS005009 | 0.11 | 1.00 |
| Reporter:  FAM-quencher | IDT |  | 0.20 | 0.08 |
| FAM-biotin | IDT |  | 0.004 | 1.55E-03 |
| LFA strips | Abingdon health | FG-FD51676 | - | 2.10 |
| **5x RT buffer** |  |  |  |  |
| MgCl2 | Sigma-Aldrich | 7786-30-3 | 0.6 | 9.30E-04 |
| KCl | Sigma-Aldrich | 60142-100 ML-F | 2 | 1.53E-03 |
| DTT | Thermo Fisher | R0861 | 0.28 | 6.46E-06 |
| Triton X | Sigma-Aldrich | 9036-19-5 | 0.24 | 1.87E-04 |
| Tris HCl (pH 8) | Sigma-Aldrich | 77-86-1 | 2 | 1.04E-04 |
| NF Water | Thermo Fisher | AM9937 | 34.3 | 0.01 |
|  |  |  | **Cost per replicate** (fluorescence) | $1.76 |
|  |  |  | **Cost per replicate** (LFA) | $3.79 |

### Equation S1. DBS Punch Capacity Calculations

Given that the DBS card thickness is fixed and assuming uniform blood distribution across the spot, we can estimate the blood volume capacity of a DBS punch (V_punch_) as a function of the area of the punch (A_punch_). Given that each half-inch Whatman 903 Proteinsaver spot has a V_punch_ of 75 – 80 µL, we can calculate the punch size scaling factor as follows:

(1) $Punch volume Scaling Factor=\frac{V_{punch}}{A_{punch}}=\frac{77.5 \mu L}{126.7 {mm}^{2}}=0.612 \mu L/{mm}^{2}$

Where 77.5 µL is the median volume capacity of 0.5 inch (126.7 mm^2^) Whatman 903 DBS spot. With the equation above, we can estimate the volumes of 3mm and 7mm diameter DBS punches as follows:

### Table S4. DBS Punch Capacity Calculation

| **Punch Diameter** | **Area**  (mm^2^) | **Estimated Volume/Punch,**  **V_punch_** (µL) |
| --- | --- | --- |
| 12.7 mm punch (0.5 in) | 126.7 | 77.5 |
| 3mm punch | 7.07 | 4.32 |
| 7mm punch | 38.5 | 23.5 |

### Equation S2. Concentration Conversion Calculations

Concentration in fmol/punch (C_punch_) was converted to molar concentration in REACTR (C_molar_) as follows:

(2) $C_{molar}=\frac{C_{punch}\times Molar Conversion Factor}{DBS_{resuspension}}\times Blood Dilution Factor$

*DBS_resuspension_* is the “100% blood” DBS resuspension volume used for the reference punch size from **Table S4**, *Molar Conversion Factor* is the factor used to convert between fmol/punch to mol/L, and *Blood Dilution Factor* accounts for the dilution of blood in REACTR.
